# From Brain Forecasts to Symptom Prediction: A Case Study in Video-Based Rehabilitation for Post-Concussive Vestibular Dysfunction

**DOI:** 10.64898/2026.12.11.26370283

**Authors:** Junhao Zhao, Jacob Kang, Vishwadeep Ahluwalia, Jason W. Allen, Nan Xu

## Abstract

Forecasting brain activity may support personalized video-based rehabilitation, but its value for predicting symptom change remains unclear. We evaluated brain-response forecasting, connectivity preservation and symptom prediction in post-concussive vestibular dysfunction (PCVD). In Human Connectome Project movie-fMRI, a ridge-regularized autoregressive model (RR-AR) achieved the most accurate forecasts when initialized with the viewer’s immediately preceding fixation. Controlled simulations showed that slower hemodynamics prolonged this early forecasting benefit and that RR-AR forecasts retained information for recovering known directed connections. In the PCVD cohort, forecasts preserved within-group functional and effective connectivity patterns more closely than patient–control differences. Across 788 viewings by 45 subacute patients, adding forecast regional BOLD summaries to film features left balanced accuracy for symptom change unchanged at 48.3%; measured fMRI also provided little benefit. Earlier symptom ratings increased balanced accuracy to 67.3%, mainly by improving recognition of unchanged symptoms, although recall for worsening decreased. Brain forecasts thus preserved network information, while symptom history provided the clearest gains in predicting individual patients’ responses.

## 1 Introduction

Video-based rehabilitation therapy (VRT) has precedents in neurological rehabilitation, including controlled exposure to moving scenes to improve tolerance of visually challenging environments (Pavlou et al., 2012; Hurtado et al., 2022). Videos provide repeatable visual experiences whose content and motion can be varied as rehabilitation progresses. However, the same video can elicit different brain responses and symptoms across individuals (Allen et al., 2021; Keshavarz et al., 2024). Personalizing VRT therefore requires understanding how video content interacts with the individual viewer and whether their response can be anticipated before exposure. Such predictions could inform the selection and progression of rehabilitation videos.

Movie-watching functional magnetic resonance imaging (fMRI) provides a way to investigate these relationships across distributed brain systems. By measuring blood-oxygen-level-dependent (BOLD) signals during viewing, it captures regional response trajectories and patterns of functional coordination across the brain (Hasson et al., 2004; Wen et al., 2018). Paired with rehabilitation-relevant videos and symptom assessments, these measurements allow researchers to examine how responses to visual input relate to the viewer’s clinical experience (Allen et al., 2021). This provides a basis for studying both shared stimulus-driven responses and individual variation, and for testing whether predicted brain responses contain information about subsequent symptoms.

Existing movie-to-fMRI models provide a computational starting point. Encoding models predict stimulus-related activity from video features, with recent approaches incorporating visual, auditory, and language information (Wen et al., 2018; d’Ascoli et al., 2025, 2026; Gokce et al., 2026). BrainVista and NeuroWorld additionally incorporate recent brain activity to forecast subsequent responses (Yin et al., 2026; Dong et al., 2026). Previous comparisons showed that fMRI history improved forecasting, particularly in regions where responses were less consistent across viewers (Zhao et al., 2026a). For prediction before exposure, this history must come from measurements collected before the video begins. We therefore initialize forecasts with pre-film fixation fMRI and generate subsequent responses using video features and the model’s preceding predictions. Because BOLD signals integrate neural activity over several seconds, hemodynamic timing may help explain why pre-film measurements remain informative after onset (Boynton et al., 1996).

Post-concussive vestibular dysfunction (PCVD) provides a concrete clinical example. Patients may experience dizziness when viewing moving scenes, such as a simulated walk through a supermarket, while graded video exposure has been investigated to improve tolerance of such environments (Hurtado et al., 2022; Keshavarz et al., 2024). Previous fMRI work found larger differences in visual–vestibular activity between provocative and neutral films in patients than in healthy controls (Allen et al., 2021). In motion-sensitive visual cortex, these differences were associated with symptom severity during a separate clinical test of gaze stability (Allen et al., 2021; Mucha et al., 2014). These findings motivate testing whether the upcoming film and pre-film brain activity can predict visual–vestibular responses and the symptom change reported after viewing.

We address three linked questions. *Predictability:* how accurately can we forecast regional brain responses, and what explains the benefit of pre-film fMRI? *Individual differences:* do forecasts preserve variation among viewers, including differences between patients and healthy controls? *Clinical utility:* do forecast brain responses improve prediction of symptom change beyond video features alone? These questions connect the ability to predict BOLD trajectories with the goal of anticipating an individual’s response to rehabilitation videos.

We first compare six linear and nonlinear forecasting models and alternative sources of initial brain activity using Human Connectome Project (HCP) movie-fMRI recordings. The viewer’s immediately preceding fixation scan supported the most accurate forecasts, with a ridge-regularized autoregressive model (RR-AR) performing best. We then use controlled, biophysically informed simulations of a visual–vestibular network to isolate the contribution of hemodynamic timing to brain-response forecasting. Holding neural trajectories fixed, we show that a later hemodynamic peak prolongs the early predictive benefit of pre-film BOLD. We also find that RR-AR forecasts preserve enough information to recover directed connections in the simulated circuit.

In the PCVD case study, we applied RR-AR to fMRI recordings collected while healthy controls and subacute PCVD patients viewed rehabilitation-relevant videos. We assessed whether the predicted responses preserved connectivity among visual and vestibular regions (Smith et al., 2023) and differences between patients and controls. Finally, we compared video features, forecast and measured fMRI, and earlier symptom ratings for predicting symptom improvement, stability, or worsening. Forecasts retained aspects of network organization and group differences but added little to symptom prediction, whereas earlier ratings mainly improved recognition of unchanged symptoms. These findings identify both the information preserved by brain forecasts and the remaining challenge of distinguishing responses to the current video from persistent symptoms and reporting habits.

## 2 Background and Related Work

### 2.1 Video-Based Rehabilitation and Visual-Motion Sensitivity

Video-based rehabilitation therapy (VRT) uses naturalistic moving scenes to provide controlled visual exposure for desensitization (Herdman and Clendaniel, 2014; Hurtado et al., 2022). In individuals with post-concussive vestibular dysfunction (PCVD), these scenes can provoke dizziness, headache, nausea, and fogginess (Allen et al., 2021). Visual-motion content can be characterized by optic flow, which describes apparent motion across successive video frames. Allen et al. (2021) compared provocative videos selected for their tendency to increase symptoms with neutral videos. Provocative videos exhibited greater mean and maximum optic flow and greater temporal variability. After each video, participants identified their predominant symptom and rated its intensity. Changes in reported symptom intensity provided a subjective measure of symptom change associated with video exposure.

### 2.2 Neuroimaging and Prediction of Symptoms

Functional neuroimaging has identified alterations in visual–vestibular processing associated with post-concussive visual-motion sensitivity. Using provocative and neutral videos during fMRI, Allen et al. (2021) found greater activation in patients than healthy controls in multisensory regions, including insular and opercular cortices. Activation in selected regions was also associated with symptom provocation measured during a separate clinical screening examination. Trofimova et al. (2021) identified altered resting-state connectivity in PCVD and associations between visual–vestibular connectivity and clinical symptom measures. These findings provide evidence of symptom-related differences in both ongoing activity and responses to visual stimulation.

Machine-learning studies have examined related diagnostic and symptom-prediction tasks. Vergara et al. (2017, 2018) used resting-state functional connectivity, including dynamic connectivity states, to distinguish individuals with mild traumatic brain injury from healthy controls. For stimulus-related discomfort, Kim et al. (2019) learned representations from EEG recorded during virtual-reality exposure and transferred them to a video-based cybersickness predictor, enabling prediction without concurrent EEG at inference. This approach provides a precedent for using physiological measurements during training to inform symptom prediction from visual content. Our clinical evaluation considers whether predicted brain responses provide additional information about symptom changes following individual rehabilitation videos.

### 2.3 Predicting Individual Brain Responses to Videos

Naturalistic viewing elicits time-locked brain responses shared across viewers, providing a foundation for predicting activity from film content (Hasson et al., 2004). Wen et al. (2018) demonstrated that deep visual features could predict fMRI responses across visual cortical regions. More recent models incorporate multiple stimulus modalities and predict responses across distributed brain regions. TRIBE combines visual, auditory, and language representations, while TRIBE v2 extends prediction across subjects and experimental conditions (d’Ascoli et al., 2025, 2026). MIRAGE combines multimodal representations through adaptive layer aggregation and temporal modeling (Gokce et al., 2026). These encoding models can represent individual differences through subject-specific components without requiring the viewer’s immediately preceding measured fMRI at inference.

A complementary approach conditions forecasts on both stimulus input and recent brain activity. BrainVista recursively predicts future fMRI states from an initial observed brain history and temporally aligned stimulus features, without accessing additional measured fMRI during rollout (Yin et al., 2026). NeuroWorld models stimulus-conditioned evolution in a latent brain-state space (Dong et al., 2026). Comparisons with and without recent fMRI further indicate that the contribution of brain history varies across regions (Zhao et al., 2026a). Building on these approaches, the present study evaluates forecasts initialized from pre-film fixation activity, examining their accuracy, their preservation of visual–vestibular response differences, and their contribution to symptom prediction in PCVD.

## 3 Methods

### 3.1 Datasets

#### HCP movie-task fMRI

We used minimally preprocessed HCP 7 T movie-task fMRI from 154 healthy adults to benchmark brain-response forecasting (WU–Minn HCP Consortium, 2018). Data were acquired across four runs (TR = 1 s), with movie excerpts lasting approximately 1–4.3 minutes, each preceded by a 20-second fixation period. Regional BOLD time series were extracted by averaging voxel signals within each of 1,000 Schaefer cortical parcels (Schaefer et al., 2018).

#### Simulated visual–vestibular brain signals

To examine how hemodynamic timing affects the predictive value of pre-stimulus BOLD, we simulated neural activity and BOLD signals in a 10-region visual–vestibular network using a biophysically informed neurohemodynamic simulation framework (Smith et al., 2011; Jian et al., 2026). Fifty simulated participants completed six cycles of 20 seconds without input followed by 30 seconds of visual stimulation to V1 (Figure 1A). A Balloon–Windkessel model generated BOLD signals with nominal response peaks at 4, 6 or 10 seconds (Figure 1B). Visual input and neural trajectories were held fixed across hemodynamic conditions within each participant (Appendix B).

**Figure 1:**
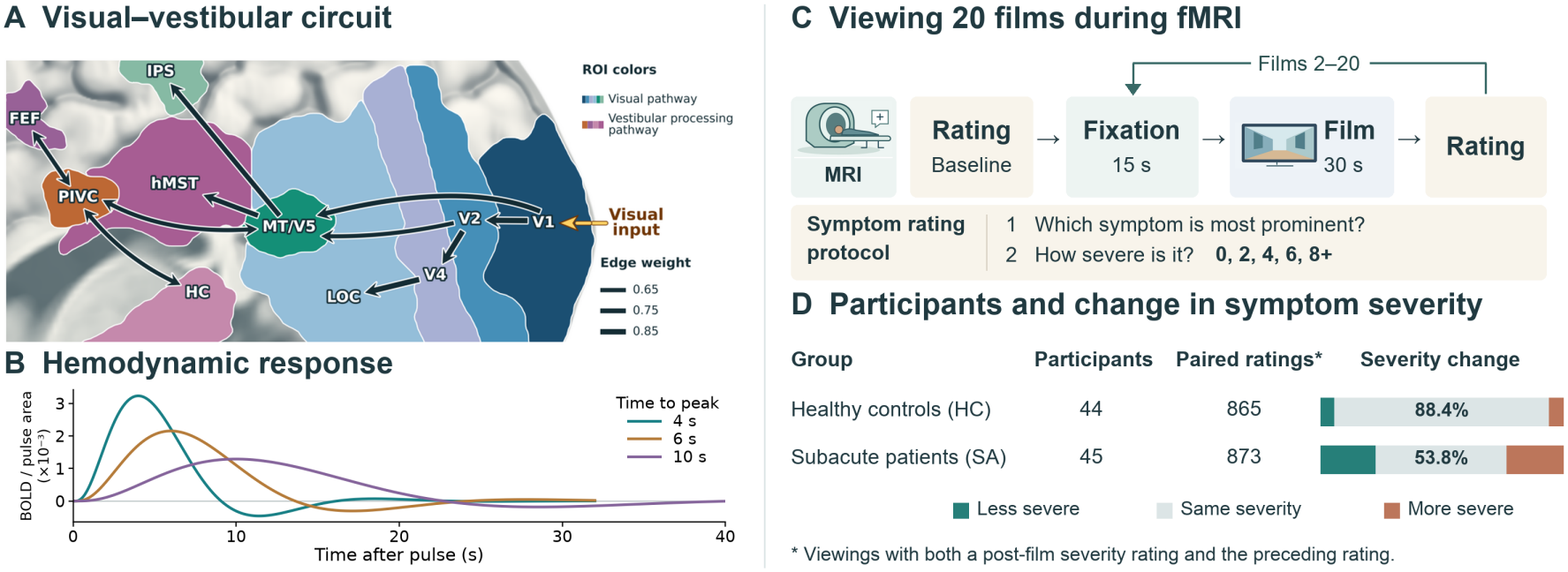
Simulated visual–vestibular fMRI (A–B) and the PCVD VRT-fMRI data (C–D). **A,** Simulated visual–vestibular circuit. **B,** Mean BOLD responses to a pulse for nominal times to peak. **C,** PCVD task and symptom ratings: before the first film and after each film. **D,** Participants, viewings with paired ratings, and changes in symptom severity by group.

#### PCVD VRT-fMRI

To assess brain-response and symptom-change prediction during VRT, we analyzed fMRI and symptom ratings from 44 healthy controls (HC) and 45 subacute patients (SA) with PCVD (Figure 1D). The parent study was approved by the Emory University Institutional Review Board (IRB00105844). Each participant watched twenty 30-second videos, ten provocative and ten neutral, each preceded by approximately 15 seconds of fixation (Figure 1C). The TR was approximately 1.2 s. We retained 428 EAGLE regions for whole-brain forecasting (Smith et al., 2023).

At baseline and after each film, participants identified their most prominent symptom and rated its severity as 0, 2, 4, 6 or 8+. Change was defined relative to the preceding rating, regardless of symptom identity, using the session baseline for the first video. Paired ratings were available for 1,738 viewings (Figure 1D); symptom prediction used 788 viewings from the 45 patients. Appendix A.2 describes viewing eligibility, preprocessing and temporal alignment.

### 3.2 Brain-response forecasting and evaluation

Figure 2 summarizes the forecasting and symptom-prediction pipeline. RR-AR predicted regional BOLD from eight consecutive video feature vectors and recent BOLD samples, with coefficients fitted by ridge regression. Video features came from a frozen V-JEPA encoder (Bardes et al., 2024; Mur-Labadia et al., 2026). The viewer’s fixation initialized the BOLD history; subsequent predictions recursively updated that history without additional measured viewing-period BOLD.

**Figure 2:**
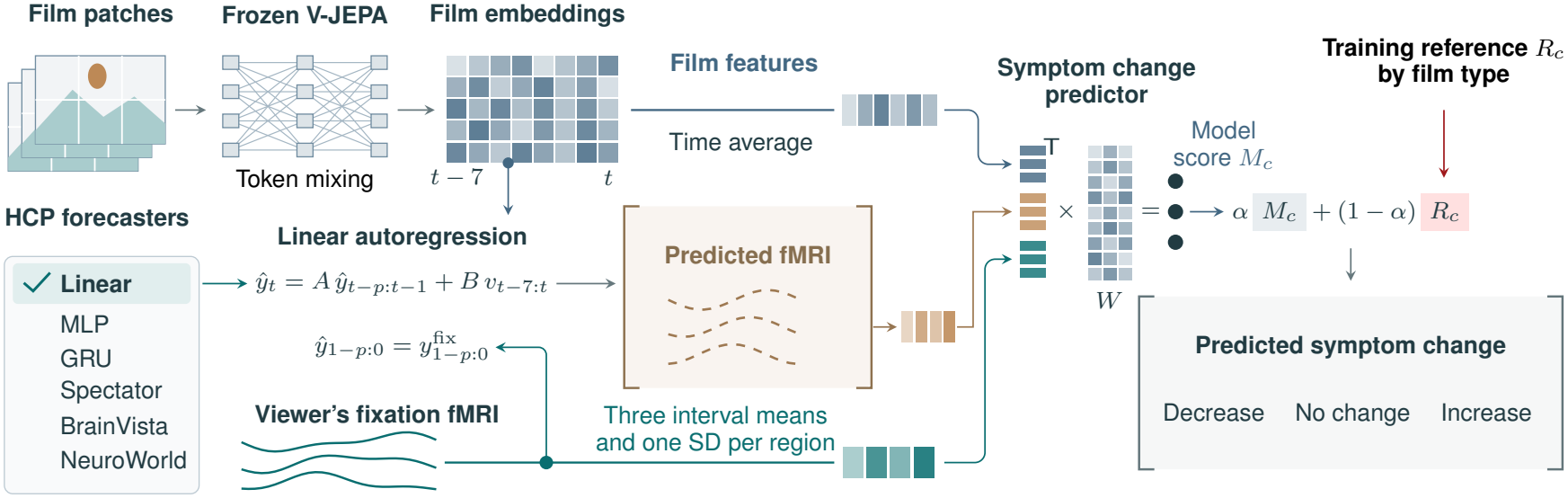
Predicting symptom change before playback. The check marks the PCVD model. Classifiers use film, fixation, film plus fixation, film plus forecast, or all three. For outcome *c*, *M_c_* is the softmax model score and *R_c_* is the class-frequency-adjusted reference from training patients viewing the same film type. Signals and features are schematic.

The HCP benchmark compared RR-AR with MLP, GRU, BrainVista, NeuroWorld and Spectator (Yin et al., 2026; Dong et al., 2026; Wei et al., 2026), together with film-only RR-stim, TRIBE v2 and MIRAGE (d’Ascoli et al., 2026; Gokce et al., 2026). Models used their respective stimulus representations and adaptations described in Appendix C. HCP participants were divided into 107 training, 15 validation and 32 test viewers. Test videos were familiar from training, but test viewers were held out. Models forecast the first 60 seconds of each video. A matched comparison across 544 test viewings varied the eight-second initialization scan by viewer, video and timing while keeping each model’s parameters and stimulus inputs fixed.

For the simulations, we selected the three best-performing forecasting models in the HCP benchmark (Section 4.1): RR-AR, MLP and Spectator. Models were fitted separately for each hemodynamic condition and forecast the complete 30-second stimulation period, with or without 15 seconds of pre-stimulus BOLD for initialization. Five participant-level folds each contained 32 training, eight validation and ten test participants. We evaluated the time-dependent percentage reduction in mean squared error from adding pre-stimulus BOLD, averaged across ten regions.

For the PCVD dataset, we used RR-AR, the best-performing model in the HCP benchmark, to forecast BOLD responses throughout each 30-second video from video features and the viewer’s preceding 15-second fixation. Training included 30 HC and 31 SA; validation and test sets each included seven participants per group. Connectivity-map evaluation used the 14 test participants. Group analyses used all 89 participants, with three-fold out-of-fold forecasts for training participants and held-out forecasts for validation and test participants.

### 3.3 Comparing measured and predicted brain activity and connectivity

For the empirical fMRI datasets, regional forecasting accuracy was assessed by temporal Pearson correlation. In HCP, we related regional accuracy and fixation-related gains to response synchrony among training viewers (leave-one-out intersubject correlation) and compared measured and predicted whole-cortex functional connectivity (FC) maps.

For simulations, we assessed accuracy using MSE over the complete 30-second stimulation period. At each second after onset, we also calculated the percentage reduction in MSE from adding pre-stimulus BOLD relative to stimulus-only forecasts, averaged across ten regions. We estimated effective connectivity (EC) from measured BOLD and forecasts from RR-AR, Spectator and MLP using Gaussian channel capacity (GCap) (Jian et al., 2026) and VAR-LiNGAM (Hyvärinen et al., 2010). AUROC and AUPRC assessed recovery of the 13 known directed connections across three hemodynamic conditions and three forecast inputs: stimulus plus fixation, fixation alone and stimulus alone. Appendix B details these analyses. PCVD map comparisons used seven held-out HC and seven held-out SA participants.

Pearson correlations compared measured and predicted FC and GCap EC maps within each group and for the SA-minus-HC difference. Group comparisons used participant-level connectivity weights from 44 HC and 45 SA participants, examining network means and individual connections among 26 vestibular regions. FC and EC group differences were tested using two-sided Welch tests. Paired forecast-minus-measured scores assessed changes in FC group effects, with 95% bootstrap confidence intervals obtained by resampling participants within diagnosis.

Participant profiles combined FC or EC among 54 visual–vestibular regions with regional BOLD variability. Five-nearest-neighbor analyses tested whether similar profiles shared a diagnosis more often than expected under diagnosis-label permutations. An additional FC analysis adjusted for overall connectivity and variability. Benjamini–Hochberg correction was applied separately to measured and forecast data within the test families specified in Appendix D, which also details viewing eligibility, aggregation, group comparisons and participant profiles.

### 3.4 Symptom prediction and evaluation

Symptom prediction focused on subacute patients because 88.4% of the 865 healthy-control viewings with paired ratings showed no change in symptom severity (Figure 1D). We classified symptom change as decrease, no change or increase (Figure 2). Inputs comprised time-averaged video embeddings, fixation summaries and forecast brain features, alone or in combination. Brain features included three successive interval means and one temporal standard deviation per region, or connectivity among the 54 visual–vestibular regions. Measured viewing-period fMRI provided a retrospective comparator.

A class-balanced ridge classifier combined the available feature kernels. Its class probabilities were mixed with a training-derived reference based on video type, using a validation-selected weight. We additionally evaluated the latest earlier symptom rating and full rating history, summarizing previous severity grades, changes and the number of earlier reports. A multinomial logistic classifier supplied history-based probabilities, combined with the base model using a validation-selected weight. Only reports preceding the current video were available as predictors.

The primary analysis used forecasts from RR-AR trained on 30 controls. Five patient-level splits each assigned 31 patients to model development and 14 to testing. Within each development set, five-fold validation selected classifier settings before refitting on all 31 patients. All viewings from a patient remained together, and input configurations used identical test sets. We reported balanced accuracy, class-specific recall and one-versus-rest AUC, calculated separately and averaged equally across splits. Test sets could overlap across splits. Appendix E describes classifier settings and additional comparisons of brain features, rating history and forecasting training cohorts.

## 4 Results

### 4.1 Predictability: Predicting Movie-Evoked Brain Responses in Unseen Viewers

Using HCP 7 T fMRI, we compared models and fMRI initialization conditions for forecasting brain responses in unseen viewers. Training and test viewers watched the same movie clips. We evaluated forecasts over the first 60 seconds of each clip, comparing measured and predicted regional time series and functional connectivity maps (Figure 3).

**Figure 3:**
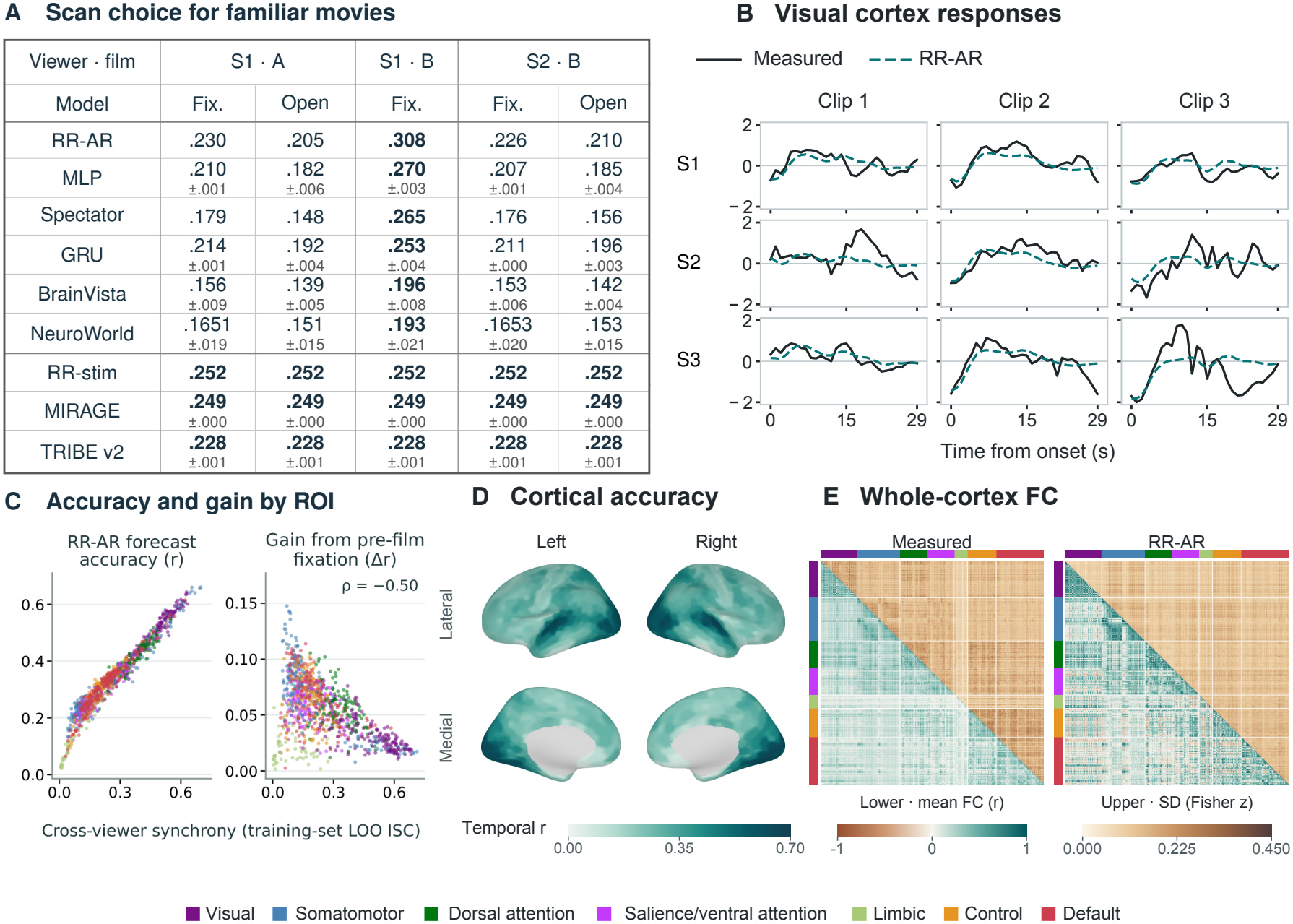
Predicting movie-evoked fMRI in HCP. **A,** Forecast accuracy (Pearson’s *r*) by initialization scan; bold indicates row maxima. S1/S2: target/other viewer; A/B: earlier/target film; Fix./Open: eight-second pre-onset fixation/post-onset fMRI. **B,** Measured (solid) and predicted (dashed) visual cortex responses for three viewers (S1–S3) and three clips. **C,** RR-AR BOLD forecast accuracy in held-out viewers (temporal *r*, left) and fixation-related gain in *r* (right), versus response similarity among training viewers (LOO ISC); each point is a parcel. **D,** Regional RR-AR forecast accuracy. **E,** Measured and predicted FC maps, with the across-viewer mean below the diagonal and SD above.

#### All six models using fMRI history performed best with the viewer’s fixation immediately before the film, and linear RR-AR ranked first among them

Across 544 test viewings, we compared five initialization conditions that varied the viewer, film and timing of the eight-second fMRI history (Figure 3A). The target viewer’s fixation immediately before the target film gave the highest accuracy for every model. Fixation before an earlier film in the same viewer and fixation before the target film in another viewer produced similar accuracy, differing by at most 0.004 in mean temporal correlation; both outperformed either post-onset initialization condition. RR-AR led the six models under every condition, but exceeded the strongest film-only baseline, RR-stim (*r* = 0.252), only with the target viewer’s immediately preceding fixation. With this initialization, RR-AR achieved *r* = 0.308, followed by MLP (0.270) and Spectator (0.265). The example trajectories show that RR-AR tracked the early rise and fall in visual cortex activity for all three viewers watching clip 2 (Figure 3B). For clip 3, it also captured S3’s lower starting point and steeper rise relative to S1, although it underestimated S3’s peak.

#### Shared responses were easier to predict; pre-film fixation helped most where responses differed across viewers

RR-AR forecast accuracy increased with response similarity among training viewers, measured by leave-one-out intersubject correlation (ISC). Many visual parcels showed both high ISC and high forecast accuracy (Figure 3C, left). Adding fixation improved accuracy in all 1,000 parcels, with larger gains at lower ISC (Spearman *ρ* = −0.50; Figure 3C, right). Gains were approximately 0.12–0.15 in *r* in several somatomotor parcels with low ISC, compared with 0.02–0.04 in many visual parcels with high ISC.

#### Forecast accuracy was highest in occipital cortex, and forecasts captured the group-average connectivity pattern

Across all 1,000 parcels, temporal correlations ranged from 0.022 to 0.664, with the highest values in bilateral occipital cortex (Figure 3D).

Measured and predicted group-average functional connectivity correlated at *r* = 0.827 across 499,500 distinct parcel pairs, the highest correlation among the nine models (Figure 3E and Appendix C.4). Agreement was lower for individual connectivity maps, with a mean correlation of 0.643 (SD 0.048 across 32 viewers).

### 4.2 Predictability and Directed Connectivity Recovery in Simulations

#### Slower hemodynamics prolonged the early benefit of pre-stimulus BOLD

We evaluated RR-AR, Spectator and MLP, the three best-performing forecasting models in the HCP benchmark (Section 4.1). For RR-AR, the MSE reduction relative to stimulus-only forecasts fell to half its initial value or less at 5, 7 and 11 seconds after stimulus onset for HRF times to peak of 4, 6 and 10 seconds, respectively (Figure 4A). Spectator and MLP also retained the early benefit longer with the 10-second peak than with the 4-second peak.

**Figure 4:**
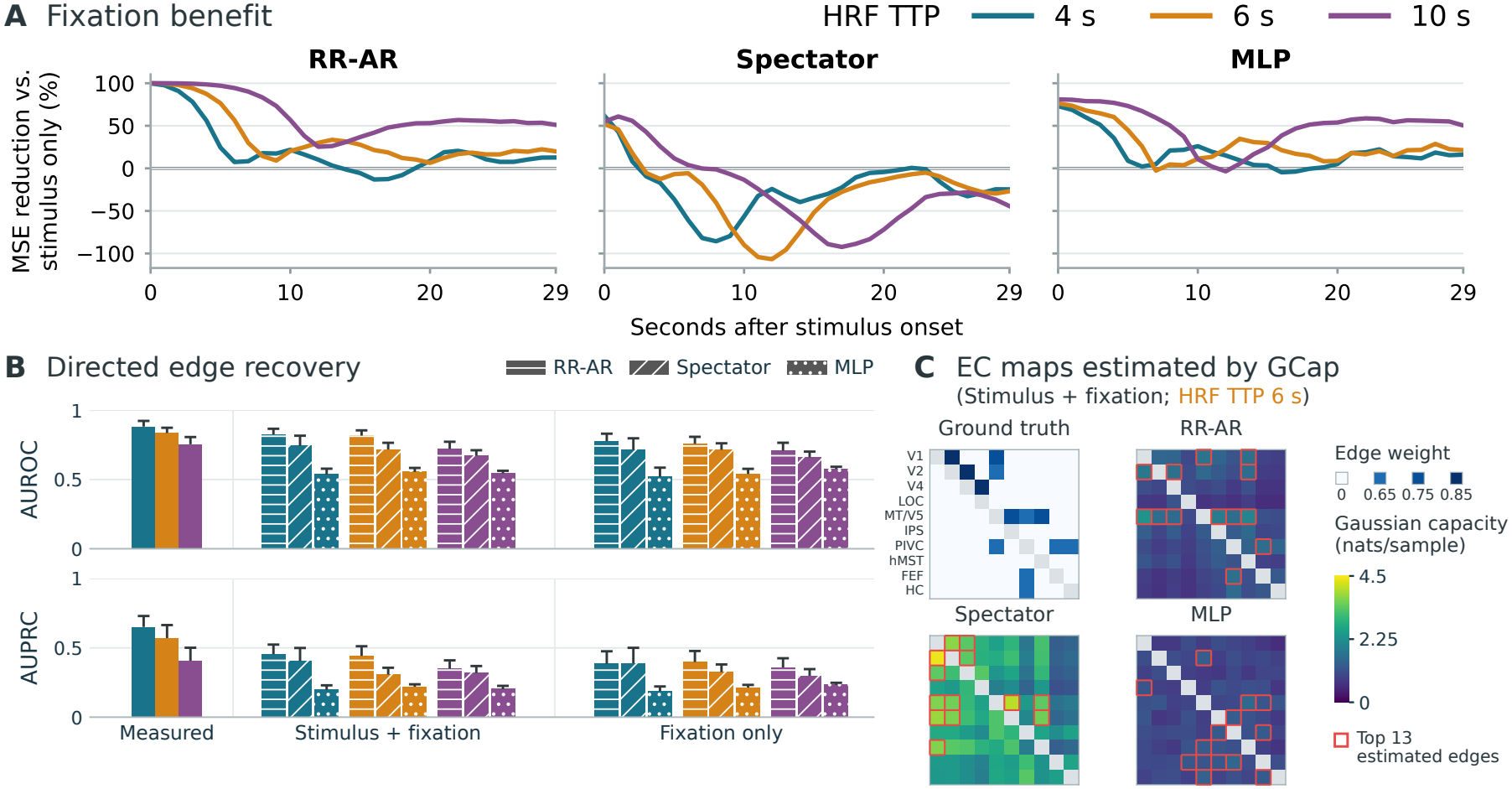
Predictability and directed edge recovery. **A,** MSE reduction (%) from adding pre-stimulus BOLD to stimulus-only forecasts, averaged over 10 regions. Colors indicate HRF time to peak. **B,** Five-fold GCap edge-recovery AUROC and AUPRC for measured BOLD and RR-AR, Spectator and MLP forecasts. **C,** Ground truth and five-fold mean GCap maps for forecasts using stimulus-plus-fixation at a 6-s HRF peak. Red outlines mark 13 highest-scoring directed edges in each estimated map. MLP results average three training seeds. VAR-LiNGAM and fold-specific results: Figure 8 and Tables 3–4.

Because stimulus input and neural activity were held fixed across conditions, these results show that slower hemodynamics can extend the predictive value of pre-stimulus BOLD.

#### RR-AR achieved the lowest MSE at the 10-second HRF peak

Full-block MSE was 2.26 for RR-AR, 3.33 for Spectator and 3.34 for MLP, in units of 10^−8^ fractional BOLD squared. RR-AR’s advantage was concentrated in the first 5 seconds (Appendix B). One possible explanation is that hemodynamic filtering, often approximated by convolution with a fixed linear kernel (Boynton et al., 1996), makes short-term BOLD dependence easier for RR-AR to capture.

#### RR-AR forecasts retained information for recovering ground-truth directed connections

With stimulus plus fixation, RR-AR yielded higher mean AUROC and AUPRC than Spectator and MLP for directed-edge recovery using both GCap and VAR-LiNGAM at all three HRF peak times (Tables 3 and 4). At the 6-s peak, seven of the 13 highest-scoring edges in the five-fold mean RR-AR map matched the ground truth (Figure 4C), compared with nine for measured BOLD (Figure 8). Across all five folds, AUROC and AUPRC were 0.82 and 0.44 for RR-AR forecasts and 0.84 and 0.57 for measured BOLD (Figure 4B).

### 4.3 Individual differences: Visual–vestibular connectivity and group differences in PCVD

RR-AR led the HCP forecasting benchmark and, with stimulus-plus-fixation input, achieved the best early BOLD prediction and directed-edge recovery among the three models across simulated HRF conditions. We therefore applied RR-AR to PCVD VRT-fMRI to assess whether its forecasts preserved visual–vestibular connectivity and patient–control differences.

#### Within-group FC and EC patterns were better preserved than patient–control differences

Across 54 visual–vestibular EAGLE regions (Smith et al., 2023) (Appendix A.3), measured and forecast FC maps correlated at *r* = 0.896 in HC and 0.869 in SA, compared with 0.249 for the SA-minus-HC difference across 1,431 region pairs (Figure 5A). For GCap EC, the corresponding correlations across 2,862 directed connections were 0.529 in HC, 0.535 in SA and 0.342 for the group difference.

**Figure 5:**
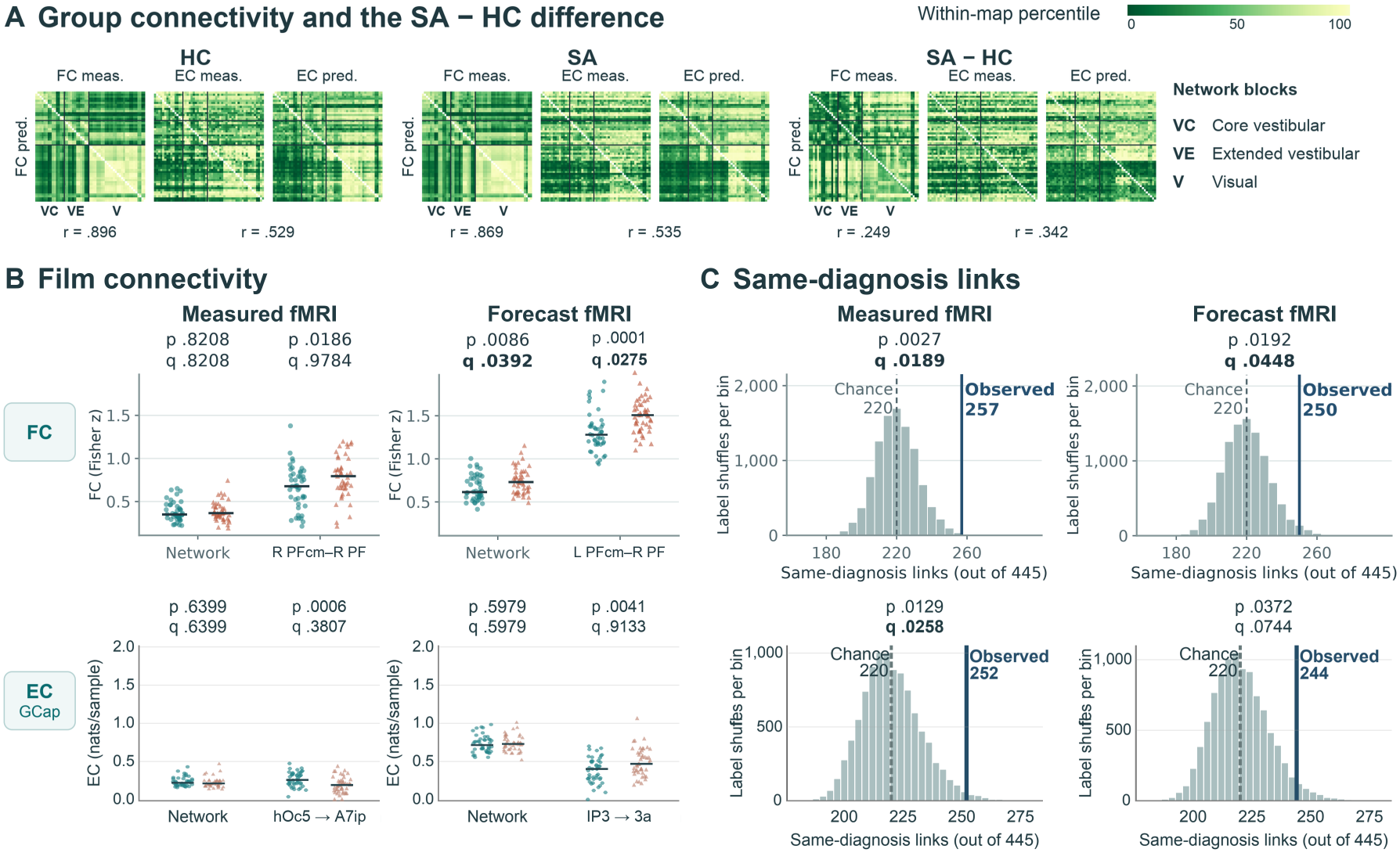
Measured and forecast visual–vestibular network patterns in PCVD. **A,** Group-average FC and GCap EC maps for seven HC and seven SA participants, and their SA-minus-HC differences. VC, VE and V denote core vestibular, extended vestibular and visual regions on both axes. FC matrices show measured values above the diagonal and forecasts below. Separate EC maps show sources in rows and targets in columns. Colors indicate within-map percentiles; Pearson *r* compares underlying measured and forecast edge values. **B–C,** Analyses of 44 HC and 45 SA participants. **B,** Participant-level mean vestibular connectivity and selected connections. For FC and EC, each column shows the connection with the smallest unadjusted SA–HC *p* value in that source. Circles denote HC, triangles SA, and bars medians. **C,** Same-diagnosis neighbor counts for profiles combining FC or EC with regional BOLD variability. Solid lines show observed counts; dashed lines show expectations under label shuffling.

#### Forecasts amplified the group difference in mean vestibular FC, while mean EC showed no significant group difference

Across 44 HC and 45 SA participants, the SA-minus-HC difference in mean vestibular FC increased from 0.005 Fisher *z* in measured data (*q* = 0.821) to 0.084 in forecasts (*q* = 0.0392), a paired increase of 0.079 (95% CI 0.024–0.132; Figure 5B). The FC connection with the smallest uncorrected group-comparison *p* value was right PF–right PFcm in recordings (*q* = 0.9784) and right PF–left PFcm in forecasts (*q* = 0.0275). Both connections showed higher FC in SA than HC in both sources. The right PF–right PFcm connection also survived correction in forecasts (*q* = 0.0476). The amplification of mean FC differences may reflect changes in the balance of shared and residual fluctuations (Appendix D.6). For mean EC, group-test *p* values were 0.64 in measured data and 0.60 in forecasts. Recordings and forecasts identified different EC edges as having the smallest group-comparison *p* value. Right hOc5 → right A7ip ranked first in recordings and 362nd in forecasts, whereas left IP3 → left 3a ranked first in forecasts and 169th in recordings. No edge survived correction across 650 directed connections in either source (minimum *q* = 0.381 measured and 0.913 forecast). An exploratory comparison of the top 20% of connections ranked by unadjusted group-comparison *p* values found 17 shared FC and 31 shared EC connections; 11 and 13, respectively, had the same sign of the SA–HC difference (Appendix D.5).

#### FC-based response profiles retained diagnostic group structure in both measured and forecast data

Profiles combined FC among 54 regions with regional BOLD variability. Of 445 nearest-neighbor links, 257 connected participants with the same diagnosis in measured fMRI (*q* = 0.0189) and 250 in forecasts (*q* = 0.0448), compared with 220 expected under label shuffling (Figure 5C). After adjustment for overall connectivity and variability, the counts were 230 in measured data (*q* = 0.5182) and 252 in forecasts (*q* = 0.0392). Replacing FC with EC yielded 252 same-diagnosis links in measured data (*q* = 0.0258) and 244 in forecasts (*q* = 0.0744); the EC association survived correction only in measured data.

### 4.4 Clinical utility: Predicting symptom change in subacute patients

We next tested whether forecast brain responses improved prediction of an individual patient’s symptom change beyond film features.

#### Adding forecast or measured fMRI provided little benefit beyond film features

ROC curves with forecast or measured connectivity largely overlapped the film-only curves (Figure 6). For worsening, film-only AUC was 0.693. Adding forecast FC or EC yielded AUCs of 0.683 and 0.685, respectively, while measured FC or EC yielded 0.684 and 0.686. Although FC-based profiles and measured EC profiles captured diagnostic group structure (Figure 5C), neither forecast nor measured connectivity improved prediction of worsening after an individual film. Regional activity summaries gave a similar result: balanced accuracy was 48.3% with film features alone, 48.3% with 428-region forecast summaries added, and 47.3% with measured summaries added instead. The forecast summaries increased recall for unchanged ratings from 2.6% to 10.8% at the expense of recall for improvement. Appendices E.3 and E.4 provide additional comparisons of brain and film features.

**Figure 6:**
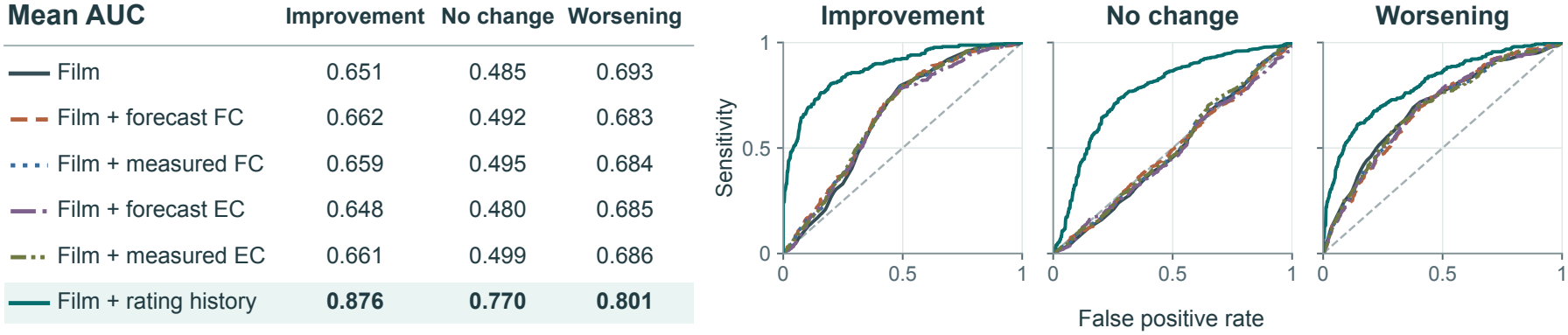
Predicting symptom change in subacute patients. Each panel compares one outcome with the other two. ROC curves and AUCs are averaged across five patient splits. Forecast FC and EC use predicted fMRI; measured FC and EC use fMRI recorded during viewing. Appendix E.3 provides the full comparison of input settings.

#### In a retrospective comparison, patients’ earlier ratings improved prediction on all five test splits

Balanced accuracy increased from 48.3% with film features alone to 51.5% with the latest earlier rating and 67.3% with full rating history (Appendix E). Adding full rating history increased AUC for unchanged symptoms from 0.485 to 0.770 and for worsening from 0.693 to 0.801 (Figure 6). The largest recall gain was for unchanged ratings, while worsening recall under the evaluated three-class decision rule fell from 67.9% to 59.3% (Table 13). Appendix E.5 details the corresponding classification errors.

## 5 Discussion and Conclusion

For video-based rehabilitation, brain-response forecasts could help anticipate how a patient will respond to an upcoming video. Our results establish the value of recent fixation for BOLD forecasting and show partial preservation of clinically relevant network patterns, while symptom prediction benefited primarily from earlier ratings.

### Predictability

In HCP, the viewer’s immediately preceding fixation provided the most useful initialization. An earlier scan from the same viewer offered little advantage over another viewer’s scan, emphasizing the importance of timing. Shared responses were easier to predict, whereas fixation helped most where responses differed across viewers. In simulations with identical neural trajectories and stimulus inputs, slower hemodynamics prolonged the early fixation benefit across all three models. Neural activity preceding onset can contribute to BOLD on both sides of onset through hemodynamic filtering (Boynton et al., 1996). RR-AR’s early advantage suggests that linear autoregression captures this continuity, providing a possible explanation for its HCP performance.

With stimulus-plus-fixation input, RR-AR achieved higher mean AUROC and AUPRC than Spectator and MLP for directed-edge recovery using both GCap and VAR-LiNGAM at all three HRF peak times. GCap recovery nevertheless remained below that from measured BOLD. These results show that forecasts can retain information for EC estimation, with recovery depending on both the estimator and hemodynamic timing.

### Individual differences

The connections between right PF and bilateral PFcm link the forecast group contrasts to inferior parietal regions involved in multisensory self-motion processing (Ruehl et al., 2022). Prior PCVD work reported increased responses in the right supramarginal gyrus and other multisensory regions, supporting the hypothesis of increased visual weighting within vestibular processing (Allen et al., 2021). Higher PF–PFcm FC is consistent with altered coordination within this network. These FC differences survived correction in forecasts but not recordings; no individual EC connection survived multiple-comparison correction in either source.

Across the broader network, forecasts preserved within-group FC and EC patterns more closely than patient–control contrasts. They also amplified the group difference in mean vestibular FC. Squared-error prediction favors averaging fluctuations whose signs are unpredictable, while ridge regularization and recursive forecasting can further attenuate variability. Without new measurements after onset, shared fluctuations can account for more of the forecast variance. Our exploratory analysis found greater residual attenuation in patients; equalizing the amplitude of the fixation-carried component nearly removed the forecast mean-FC group difference (Appendix D.6). This suggests that stronger forecast group contrasts partly reflect changes in signal composition, rather than necessarily stronger disease-related effects.

### Clinical utility

FC-based profiles in both sources, and measured EC profiles, captured diagnosis-associated structure. Nevertheless, adding forecast or measured connectivity to film features provided little benefit for symptom prediction. The limited gain from measured fMRI suggests that forecast error alone cannot explain this result. Changing the forecaster’s training cohort altered balanced accuracy by less than one percentage point (Appendix E.6). Other brain representations or classifiers may capture variation between viewings more effectively.

Earlier ratings increased balanced accuracy from 48.3% to 67.3%, mainly by improving recognition of unchanged ratings. Worsening AUC also rose from 0.693 to 0.801, although worsening recall fell from 67.9% to 59.3% under the evaluated three-class decision rule. Thus, better discrimination did not improve detection of every outcome at that decision rule. The value of rating history is consistent with evidence that repeated symptom assessments capture activity-related fluctuations and predict recovery after concussion (Sufrinko et al., 2019). Symptoms can also accumulate during repeated visual-motion tasks in patients with vestibular disorders (Whitney et al., 2013). Earlier ratings may therefore reflect ongoing symptom burden and cumulative exposure, although our analysis did not separate these contributions. Improved recognition of unchanged categories does not establish sensitivity to clinically meaningful change, which concussion responsiveness studies assess against patient-perceived improvement (Langevin et al., 2022). For video-based rehabilitation, the clinical value of brain forecasts depends on whether adding them improves prediction of clinically meaningful symptom changes beyond video features and prior symptom ratings.

## Data Availability

The Human Connectome Project Young Adult 7 T movie-watching fMRI data are available through ConnectomeDB. For PCVD, we conducted a secondary analysis of existing de-identified task-fMRI and symptom-rating data from the Emory University and Shepherd Center study. The simulated data were generated as described in Appendix B.

## Acknowledgements

This work was supported in part by National Institutes of Health grant R00NS123113 (Nan Xu) and by the University of Maryland Grand Challenges Impact Award for the Predictive Biology Hub for Human and Environmental Health (Nan Xu).

Data were provided in part by the Human Connectome Project, WU-Minn Consortium (principal investigators: David Van Essen and Kamil Ugurbil; award 1U54MH091657), with support from the 16 NIH institutes and centers that support the NIH Blueprint for Neuroscience Research and from the McDonnell Center for Systems Neuroscience at Washington University. The de-identified PCVD task-fMRI and behavioral data were provided by the Emory University–Shepherd Center study team.

We thank Russell K. Gore and Jeremy Smith for helpful feedback.

## A Dataset preparation

### A.1 HCP data preparation and temporal alignment

#### Film presentations

Each viewer saw 5, 4, 5 and 4 film excerpts across the four runs. Repeated content accounted for the 18 presentations of 15 distinct clips. Each presentation formed a separate sequence paired with the film version that the viewer saw. The 154 viewers contributed 616 runs and 2,772 presentations. All four runs from each viewer belonged to the same set, yielding 1,926 training, 270 validation and 576 test presentations.

#### Regional signals

The regional time series followed the preprocessing in Zhao et al. (2026a). Nearest-neighbor interpolation preserved the discrete labels of the 1,000-parcel, seven-network Schaefer atlas (Schaefer et al., 2018) when resampling the 2-mm label image onto the 1.6-mm BOLD grid. At each acquisition, the mean voxel signal within each parcel defined its BOLD value. The supplied hp2000-clean data underwent no additional temporal filtering or per-record target normalization.

Each parcel’s training-set mean and population standard deviation determined the standardization of its BOLD time course in all three sets. The standard deviation had a lower bound of 10^−4^.

#### Alignment

In the V-JEPA encoder, token mixing combines information across patches of the input video clip. Averaging consecutive pairs of 2-Hz feature vectors yielded one vector per second. Following Zhao et al. (2026a), each BOLD sample at time *t* was paired with the film feature vector from *t* − 3 seconds. This shift preceded construction of the feature windows in Appendix C and applied only once. For each feature dimension, the mean and standard deviation came from the available training values, with each shared sequence counted once. Missing entries were set to zero after standardization.

#### Paired scan sources

Each condition in Figure 3A used the same target viewer’s first 60 seconds of clip B as ground truth. Only the eight input volumes varied at inference. No subsequent measurements entered the forecast. An eligible target B had to follow a clip A with different content, according to presentation order within runs and acquisition order across runs. Each test viewer contributed 17 targets (32 × 17 = 544). For the two earlier-clip conditions, each target’s score was the mean over eligible A clips. For the two other-viewer conditions, the scan came from the next test viewer in a fixed circular ordering of those who saw the same version of B.

### A.2 PCVD preprocessing and target selection

#### Input fMRI

Each participant’s task scan comprised 1,025 BOLD volumes sampled approximately every 1.2 s. The supplied images were already in MNI152NLin6Asym space on a 91 × 109 × 91 grid of 2-mm isotropic voxels. The following steps converted each continuous scan into regional time courses and aligned those measurements to the films.

#### Atlas registration

The seven EAGLE449 label maps share the 1-mm anatomical template MNI152_T1_2009c (Smith et al., 2023). To locate the same regions on the PCVD grid, ANTs registered this T1-weighted image to the 2-mm TemplateFlow MNI152NLin6Asym T1-weighted image. The EAGLE template was the moving image and the TemplateFlow template was the fixed reference. Rigid registration first aligned position and orientation. Affine registration then allowed differences in scale and shear. Both stages used mutual information. Symmetric diffeomorphic registration (SyN) subsequently aligned local anatomy using cross-correlation (Avants et al., 2008). The alignment check consisted of a visual comparison of the warped and fixed templates. All participants shared this template-to-template transform.

#### Regional BOLD extraction

One native label required a refinement before transfer to the BOLD grid. The published left middle occipital gyrus label occupied only two 1-mm voxels and disappeared on the 2-mm grid. Its replacement comprised the voxels of Brainnetome label 199 that fell outside all other EAGLE regions and had a template gray-matter probability of at least 0.5. All surviving components were retained. The same fitted transform carried each of the seven label maps to the BOLD grid. Nearest-neighbor interpolation assigned each target voxel the integer region label at the nearest source voxel. The refined left middle occipital gyrus occupied 54 voxels on this grid.

At each time point, a region’s BOLD value was the arithmetic mean across its labeled voxels, restricted to the run’s brain mask when available. Extraction proceeded independently for each atlas component, so a voxel shared by two components contributed to both regional means. Each run yielded a 1,025 × 449 matrix with the same column order. The median raphe label had no voxels on the target grid and its column remained missing throughout.

#### Motion censoring and offline denoising

A volume and its immediate neighbors were masked if framewise displacement exceeded 0.5 mm, standardized DVARS (frame-to-frame BOLD intensity change) exceeded 1.5, or the supplied motion-outlier flag was set. Non-steady-state volumes and volumes missing either motion metric were also masked. All volumes kept their original timestamps. For each run, least-squares regression on valid volumes removed nuisance variation from the regional signals. Regressors comprised six motion parameters, their first differences, the squares of both sets, white-matter and cerebrospinal-fluid signals, the supplied cosine drift terms, and an intercept. The fit used the full run offline, including for the cleaned fixation signals.

#### Fixation and movie alignment

The recorded onset of each film identified the preceding 15-s fixation period in that viewer’s scan. Depending on the scan clock, the full interval contained 12 or 13 acquisitions. The input had 13 positions, with missing entries masked. Each movie target was paired with the acquisition three TRs earlier. Its visual vector was the mean of the 2-Hz features over the corresponding 1.2-s interval, truncated at film offset. Intervals outside the film contributed zero. Movie-response targets used the original acquisition times and their validity masks. Only the film and the viewer’s pre-film measurements entered the forecast.

#### Selection of prediction targets

The selection criterion was short-lag autocorrelation in offline-cleaned movie responses from 78 training participants (1,379 eligible viewings): 30 healthy controls, 31 subacute patients and 17 chronic patients. The first two groups formed the 61-person RR-AR training set for the connectivity analysis. All forecasting validation and test participants were excluded from region selection. For each region and viewing, the longest continuous segment with at least 12 valid time points supplied the Ljung–Box statistic at lags of one to three repetition times. The reference for each segment length was the mean statistic from 100,000 independent Gaussian white-noise sequences of that length. Film-level differences between observed and reference statistics were averaged within each viewer. Regions with at least 35 contributing viewers entered a one-sided one-sample *t*-test of whether the mean difference exceeded zero. After Benjamini–Hochberg correction across regions (*q <* 0.05), 428 of 448 measurable regions showed excess short-lag autocorrelation. The other 20 measurable regions did not meet the threshold. The same 428 columns, in atlas order, defined the regional fixation inputs and whole-brain prediction targets.

#### Viewing eligibility for symptom prediction

Of 873 subacute patient viewings with paired severity ratings, 812 had a recorded preceding symptom category, met viewing-period fMRI quality criteria and could be matched to the imaging features. A further 24 lacked enough usable pre-film fixation data to estimate a correlation for any region pair, leaving 788 viewings across all 45 patients (Appendix E.1).

### A.3 Visual and vestibular regions

The 54 regions in Figure 5A are the union of three regional sets based on the EAGLE atlas (Smith et al., 2023). The vestibular connectivity analysis (Section 3.3) combined the core and extended groups in Table 1. The visual set comprises the 28 Eickhoff labels in the visual group and the two Brainnetome middle occipital labels. Both hOc5 labels already belong to the extended set. The union therefore contains 26 + 30 − 2 = 54 distinct regions. The refined left mOccG described in Appendix A.2 enters the visual set.

**Table 1:** Nested PCVD region sets. Each label identifies one ROI in each hemisphere.

| ROI group | New bilateral labels | ROIs added | Cumulative ROIs |
|---|---|---|---|
| Core vestibular | PIC, IPL PFcm, IPL PF, OP2, A37dl, VestibN, A23c | 14 | 14 |
| + Extended vestibular | AIPS IP3, PSC 2, PSC 3a, hOc5, A7ip, A2 | 12 | 26 |
| + Visual | FG1, FG2, FG3, FG4, hOc1, hOc2, hOc3d, hOc3v, hOc4d, hOc4la, hOc4lp, hOc4v, hOc6, mOccG | 28 | 54 |

## B Simulated neural and BOLD signals

### B.1 Visual input and neural dynamics

Each simulated participant had a single neural trajectory shared across all three hemodynamic conditions. The 50 participants shared the simulated stimulus input and coupling matrix in Figure 1A. Independent background activity gave each participant a different trajectory. Numerical integration used a step of *δ* = 0.005 s, 40 s of padding at each end and a base random seed of 1. The retained 300 s comprised six cycles. Visual input began at 20, 70, 120, 170, 220 and 270 s and lasted 30 s each time.

#### Simulated stimulus input

Let *g*_0_ and the innovations *ɛ_k_* be independent standard normal draws. With *ρ* = exp(−*δ/*0.5), the process generating the stimulus input followed 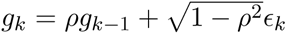. The visual drive *u_k_* was 1 + 0.8 tanh(*g_k_*) during stimulation and zero otherwise. Only V1 received this input directly.

#### Participant-specific activity

The 10-dimensional neural state *z_k_* followed the Euler update

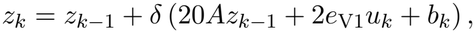

where *e*_V1_ selects V1, *A_ij_* couples source *j* to target *i*, and *b_k_* is the regional background input. Initial states were independent normal draws with mean zero and standard deviation 0.1. Each region started in the low-input state. In each step it switched from low to high with probability 1 − exp(−0.1*δ*) or from high to low with probability 1 − exp(−0.4*δ*). The input after each transition was Gaussian, with mean 0 in the low state and 1 in the high state. Both states had a standard deviation of 0.05.

All diagonal entries of *A* were −1.5. Table 2 gives all nonzero off-diagonal entries. Each arrow points from source to target.

**Table 2:** Directed connections in the simulated circuit.

| Weight | Directed connections |
|---|---|
| 0.85 | V1 → V2, V2 → V4, V4 → LOC |
| 0.75 | V1 → MT/V5, MT/V5 → IPS, MT/V5 → hMST |
| 0.65 | V2 → MT/V5, PIVC → MT/V5, MT/V5 → PIVC, PIVC → FEF, PIVC → HC, FEF → PIVC, HC → PIVC |

### B.2 Hemodynamic response and sampling

A Balloon–Windkessel model converted each region’s neural signal *z* into a BOLD time course. The vasodilatory signal *s*, blood flow *f*, venous volume *v* and deoxyhemoglobin content *q* started at (0, 1, 1, 1). In local hemodynamic time, the update used

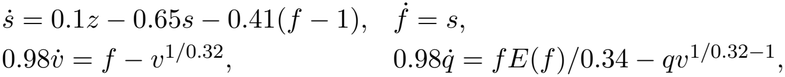

where *E*(*f*) = 1 − (1 − 0.34)^1^*^/f^*. The fractional BOLD signal was

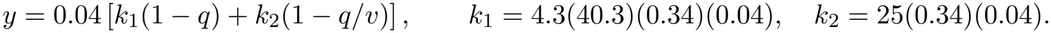

The echo time was 0.04 s. The intravascular-to-extravascular signal ratio was 1, giving a coefficient of zero for the separate volume term.

#### Changing the time to peak

For each nominal peak *T* of 4, 6 or 10 s, the regional center was *T* (1 + *d/*100) rounded to the integration grid. In the order V1, V2, V4, LOC, MT/V5, IPS, PIVC, hMST, FEF and HC, the offsets *d* were 0.8, −3.2, 2.4, −0.8, −4, 4, 0.4, 3.2, −1.6 and −0.4 percent. Participant-specific target peaks varied around each center with a nominal standard deviation of 0.01*T*, bounded by 0.95*T* and 1.05*T*. The positive peak following a one-step neural pulse at rest served as the calibration target for the local integration time scale. Changing this scale left the neural trajectory and visual drive unchanged. The simulation sampled the neural signal and fractional BOLD once per second without added measurement noise.

#### Forecast errors

All settings in Figure 4 used the same five participant splits. Within each fold, each region’s training standard deviation scaled its BOLD signal, and the training standard deviation of the drive scaled the simulated stimulus input. These scales were constant across blocks and time. Each model forecast the response directly. Errors were computed in fractional BOLD after restoring the regional scale.

For region *a* and second *t*, let 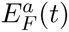 and 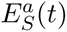 denote the mean squared errors with and without pre-stimulus BOLD, respectively. Each error averages the same 50 held-out participants and six blocks per participant. Figure 4 plots 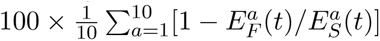. MLP scores were calculated separately for each training seed and then averaged. The time to half the initial gain is a descriptive summary of this curve. It is the first sampled second at which the score falls to or below half the score at second zero.

The late rise in RR-AR’s curve in Figure 4 reflected a worsening stimulus-only forecast. With a 10-second BOLD peak, both RR-AR forecasts became less accurate between seconds 12 and 29, but error grew faster with stimulus alone. At second 29, adding the pre-stimulus scan reduced error by 51% in the original comparison. When both fits could select their stimulus input window on the validation set, this gain fell to 0.5%. The rebound therefore offers little evidence that the scan became more informative late in the stimulation period.

Among models given both stimulus and pre-stimulus fMRI, RR-AR’s advantage in mean squared error was concentrated in the first 5 seconds at all three BOLD peak times. For example, with a 10-second peak, early error was 0.07 for RR-AR, 1.26 for Spectator and 2.90 for MLP (in 10^−8^ fractional BOLD squared). Over the final 10 seconds, MLP had a slight advantage at all three peak times (3.32 versus 3.44 for RR-AR at the 10-second peak).

### B.3 Effective connectivity analysis

#### Estimation windows

At each HRF time to peak (4, 6, or 10 s), we estimated effective connectivity from measured BOLD and held-out forecasts from RR-AR, Spectator, and MLP under three input conditions: stimulus plus fixation, fixation only, or stimulus only. For RR-AR, the stimulus-plus-fixation and stimulus-only fits selected the stimulus window on the validation set from the same candidate lengths (1, 4, 8, 12, and 16 samples). For each input, we used the same six stimulation blocks, each containing 30 samples at 1 Hz (0–29 s after onset). We fit each block independently, standardized each ROI within that block, and constructed all lagged predictors from samples within that block. Fixation BOLD served as a forecasting input and fell outside the EC estimation windows.

#### Estimators and edge scores

For GCap, we fit a separate nonnegative finite impulse response filter for each ordered pair of ROIs. We used Bayesian information criterion (BIC) to select the filter length, allowing 0–10 taps and lags up to 9 s. All orders used the same 21 target samples. We scored each edge by the Gaussian capacity (nats/sample) of the fitted filter and its residual noise variance using spectral water filling with a 512-point Fourier transform and unit input power. A zero-tap fit received a score of zero. For VAR-LiNGAM, we fit all ten ROIs jointly using a VAR(1) without an intercept, followed by DirectLiNGAM on the VAR residuals, with structural-coefficient pruning disabled. The BIC routine evaluated lag 1 as its sole candidate. When the residual covariance was not positive definite for BIC evaluation, we used the same fixed-lag fit with BIC disabled. This occurred in 79 of 90 stimulus-only blocks for RR-AR, 53 of 90 for Spectator, and 0 of 270 for MLP across three training seeds. The score for *i* → *j* was the absolute lag-1 structural coefficient |(*B*_1_)*_ji_*|, where *B*_1_ = (*I* − *B*_0_)*M*_1_, *B*_0_ is the contemporaneous coefficient matrix, and *M*_1_ is the reduced-form VAR coefficient matrix.

#### Averaging and evaluation

We first averaged the six block scores edgewise for each realization or shared forecast. We then computed AUROC and AUPRC (average precision) by ranking the 90 off-diagonal scores against the 13 known directed edges. For MLP, we averaged AUROC and AUPRC across three training seeds within each realization or shared forecast before aggregation. Tables 3 and 4 report means and sample SDs across 10 held-out realizations per fold or 50 across all five folds. For stimulus-only input, the shared forecast yielded one score per fold and a mean and sample SD across five forecasts when pooled. Figure 7 shows these metrics for Fold 1 and for all five folds pooled. For the maps in Figure 8, we averaged the block-averaged edge scores across all 50 realizations or across the five shared stimulus-only forecasts. For MLP maps, we first averaged edge scores across three training seeds within each realization or shared forecast. Orange outlines indicate the 13 highest-scoring off-diagonal entries of each mean map. In Figure 8, colors show within-map percentiles of off-diagonal edge scores on a shared color scale (*γ* = 2.5) to emphasize the highest-ranked edges.

**Table 3:** GCap directed-edge recovery by held-out fold and across all five folds. Measured BOLD provides a common baseline for RR-AR, Spectator, and MLP within each fold and HRF condition.

|  |  |  | HRF TTP 4 s |  | HRF TTP 6 s |  | HRF TTP 10 s |  |
| Fold | BOLD source | Forecast input | AUROC | AUPRC | AUROC | AUPRC | AUROC | AUPRC |
|---|---|---|---|---|---|---|---|---|
| 1 | Measured |  | 0.879 ± 0.041 | 0.656 ± 0.064 | 0.832 ± 0.021 | 0.539 ± 0.094 | 0.743 ± 0.065 | 0.355 ± 0.095 |
|  | RR-AR | Stimulus + fixation | 0.828 ± 0.034 | 0.470 ± 0.092 | 0.813 ± 0.028 | 0.463 ± 0.059 | 0.741 ± 0.058 | 0.368 ± 0.069 |
|  |  | Fixation only | 0.770 ± 0.055 | 0.377 ± 0.076 | 0.747 ± 0.052 | 0.411 ± 0.080 | 0.729 ± 0.057 | 0.373 ± 0.068 |
|  |  | Stimulus only | 0.811 | 0.325 | 0.845 | 0.454 | 0.608 | 0.190 |
|  | Spectator | Stimulus + fixation | 0.733 ± 0.044 | 0.384 ± 0.049 | 0.700 ± 0.043 | 0.311 ± 0.043 | 0.690 ± 0.035 | 0.329 ± 0.056 |
|  |  | Fixation only | 0.692 ± 0.045 | 0.315 ± 0.046 | 0.711 ± 0.048 | 0.340 ± 0.054 | 0.683 ± 0.034 | 0.319 ± 0.053 |
|  |  | Stimulus only | 0.846 | 0.424 | 0.855 | 0.395 | 0.750 | 0.322 |
|  | MLP | Stimulus + fixation | 0.514 ± 0.014 | 0.165 ± 0.006 | 0.544 ± 0.020 | 0.220 ± 0.019 | 0.543 ± 0.018 | 0.193 ± 0.019 |
|  |  | Fixation only | 0.571 ± 0.020 | 0.211 ± 0.009 | 0.537 ± 0.027 | 0.205 ± 0.018 | 0.590 ± 0.009 | 0.222 ± 0.017 |
|  |  | Stimulus only | 0.605 | 0.212 | 0.704 | 0.324 | 0.706 | 0.297 |
| 2 | Measured |  | 0.878 ± 0.034 | 0.619 ± 0.086 | 0.830 ± 0.047 | 0.578 ± 0.092 | 0.749 ± 0.059 | 0.418 ± 0.089 |
|  | RR-AR | Stimulus + fixation | 0.791 ± 0.044 | 0.402 ± 0.063 | 0.793 ± 0.045 | 0.397 ± 0.034 | 0.733 ± 0.043 | 0.366 ± 0.064 |
|  |  | Fixation only | 0.745 ± 0.070 | 0.373 ± 0.098 | 0.760 ± 0.046 | 0.379 ± 0.068 | 0.722 ± 0.038 | 0.374 ± 0.083 |
|  |  | Stimulus only | 0.783 | 0.318 | 0.612 | 0.227 | 0.596 | 0.358 |
|  | Spectator | Stimulus + fixation | 0.828 ± 0.054 | 0.535 ± 0.091 | 0.718 ± 0.044 | 0.294 ± 0.059 | 0.694 ± 0.034 | 0.346 ± 0.041 |
|  |  | Fixation only | 0.818 ± 0.046 | 0.539 ± 0.097 | 0.756 ± 0.036 | 0.367 ± 0.036 | 0.685 ± 0.031 | 0.310 ± 0.039 |
|  |  | Stimulus only | 0.805 | 0.326 | 0.830 | 0.356 | 0.719 | 0.263 |
|  | MLP | Stimulus + fixation | 0.565 ± 0.014 | 0.202 ± 0.009 | 0.590 ± 0.012 | 0.239 ± 0.015 | 0.527 ± 0.018 | 0.180 ± 0.012 |
|  |  | Fixation only | 0.429 ± 0.012 | 0.136 ± 0.004 | 0.567 ± 0.015 | 0.233 ± 0.021 | 0.579 ± 0.017 | 0.229 ± 0.012 |
|  |  | Stimulus only | 0.358 | 0.164 | 0.668 | 0.377 | 0.683 | 0.399 |
| 3 | Measured |  | 0.878 ± 0.046 | 0.677 ± 0.083 | 0.848 ± 0.033 | 0.586 ± 0.088 | 0.767 ± 0.047 | 0.419 ± 0.071 |
|  | RR-AR | Stimulus + fixation | 0.844 ± 0.051 | 0.462 ± 0.068 | 0.829 ± 0.046 | 0.479 ± 0.087 | 0.720 ± 0.070 | 0.343 ± 0.077 |
|  |  | Fixation only | 0.789 ± 0.018 | 0.373 ± 0.054 | 0.775 ± 0.056 | 0.434 ± 0.062 | 0.724 ± 0.067 | 0.379 ± 0.073 |
|  |  | Stimulus only | 0.824 | 0.352 | 0.808 | 0.344 | 0.613 | 0.298 |
|  | Spectator | Stimulus + fixation | 0.785 ± 0.053 | 0.426 ± 0.045 | 0.739 ± 0.072 | 0.319 ± 0.051 | 0.664 ± 0.039 | 0.323 ± 0.042 |
|  |  | Fixation only | 0.773 ± 0.056 | 0.441 ± 0.081 | 0.704 ± 0.054 | 0.308 ± 0.032 | 0.661 ± 0.037 | 0.305 ± 0.038 |
|  |  | Stimulus only | 0.888 | 0.510 | 0.863 | 0.445 | 0.783 | 0.398 |
|  | MLP | Stimulus + fixation | 0.569 ± 0.015 | 0.233 ± 0.016 | 0.527 ± 0.013 | 0.205 ± 0.012 | 0.538 ± 0.014 | 0.195 ± 0.016 |
|  |  | Fixation only | 0.470 ± 0.022 | 0.185 ± 0.018 | 0.539 ± 0.021 | 0.217 ± 0.016 | 0.573 ± 0.011 | 0.240 ± 0.019 |
|  |  | Stimulus only | 0.476 | 0.161 | 0.626 | 0.294 | 0.668 | 0.304 |
| 4 | Measured |  | 0.902 ± 0.033 | 0.674 ± 0.066 | 0.843 ± 0.039 | 0.590 ± 0.107 | 0.755 ± 0.044 | 0.388 ± 0.056 |
|  | RR-AR | Stimulus + fixation | 0.824 ± 0.028 | 0.464 ± 0.056 | 0.821 ± 0.026 | 0.411 ± 0.042 | 0.690 ± 0.031 | 0.332 ± 0.037 |
|  |  | Fixation only | 0.787 ± 0.050 | 0.425 ± 0.102 | 0.747 ± 0.042 | 0.360 ± 0.080 | 0.669 ± 0.031 | 0.328 ± 0.039 |
|  |  | Stimulus only | 0.832 | 0.410 | 0.664 | 0.314 | 0.562 | 0.171 |
|  | Spectator | Stimulus + fixation | 0.673 ± 0.038 | 0.351 ± 0.051 | 0.711 ± 0.017 | 0.296 ± 0.042 | 0.675 ± 0.041 | 0.319 ± 0.044 |
|  |  | Fixation only | 0.625 ± 0.022 | 0.333 ± 0.060 | 0.696 ± 0.024 | 0.290 ± 0.057 | 0.647 ± 0.049 | 0.296 ± 0.038 |
|  |  | Stimulus only | 0.852 | 0.410 | 0.803 | 0.326 | 0.653 | 0.284 |
|  | MLP | Stimulus + fixation | 0.561 ± 0.013 | 0.227 ± 0.013 | 0.535 ± 0.011 | 0.214 ± 0.007 | 0.551 ± 0.016 | 0.237 ± 0.016 |
|  |  | Fixation only | 0.530 ± 0.024 | 0.184 ± 0.016 | 0.495 ± 0.039 | 0.214 ± 0.015 | 0.574 ± 0.018 | 0.233 ± 0.013 |
|  |  | Stimulus only | 0.563 | 0.212 | 0.593 | 0.269 | 0.547 | 0.222 |
| 5 | Measured |  | 0.872 ± 0.050 | 0.630 ± 0.091 | 0.823 ± 0.047 | 0.562 ± 0.097 | 0.756 ± 0.052 | 0.454 ± 0.131 |
|  | RR-AR | Stimulus + fixation | 0.839 ± 0.025 | 0.474 ± 0.049 | 0.826 ± 0.038 | 0.461 ± 0.083 | 0.717 ± 0.045 | 0.346 ± 0.043 |
|  |  | Fixation only | 0.788 ± 0.061 | 0.378 ± 0.116 | 0.758 ± 0.061 | 0.404 ± 0.099 | 0.696 ± 0.070 | 0.338 ± 0.059 |
|  |  | Stimulus only | 0.792 | 0.360 | 0.750 | 0.425 | 0.558 | 0.165 |
|  | Spectator | Stimulus + fixation | 0.695 ± 0.043 | 0.331 ± 0.059 | 0.714 ± 0.051 | 0.317 ± 0.054 | 0.635 ± 0.021 | 0.275 ± 0.048 |
|  |  | Fixation only | 0.661 ± 0.039 | 0.316 ± 0.055 | 0.703 ± 0.049 | 0.321 ± 0.066 | 0.623 ± 0.022 | 0.262 ± 0.059 |
|  |  | Stimulus only | 0.806 | 0.430 | 0.824 | 0.446 | 0.673 | 0.285 |
|  | MLP | Stimulus + fixation | 0.469 ± 0.022 | 0.163 ± 0.011 | 0.577 ± 0.020 | 0.220 ± 0.013 | 0.559 ± 0.014 | 0.205 ± 0.010 |
|  |  | Fixation only | 0.598 ± 0.021 | 0.223 ± 0.022 | 0.561 ± 0.030 | 0.198 ± 0.007 | 0.561 ± 0.012 | 0.239 ± 0.012 |
|  |  | Stimulus only | 0.697 | 0.305 | 0.791 | 0.443 | 0.746 | 0.393 |
| All | Measured |  | 0.882 ± 0.041 | 0.651 ± 0.079 | 0.835 ± 0.038 | 0.571 ± 0.094 | 0.754 ± 0.052 | 0.407 ± 0.094 |
|  | RR-AR | Stimulus + fixation | 0.825 ± 0.041 | 0.454 ± 0.070 | 0.816 ± 0.038 | 0.442 ± 0.070 | 0.720 ± 0.052 | 0.351 ± 0.059 |
|  |  | Fixation only | 0.776 ± 0.055 | 0.385 ± 0.090 | 0.758 ± 0.050 | 0.398 ± 0.080 | 0.708 ± 0.057 | 0.359 ± 0.067 |
|  |  | Stimulus only | 0.809 ± 0.021 | 0.353 ± 0.036 | 0.736 ± 0.097 | 0.353 ± 0.091 | 0.588 ± 0.026 | 0.237 ± 0.087 |
|  | Spectator | Stimulus + fixation | 0.743 ± 0.073 | 0.406 ± 0.094 | 0.716 ± 0.048 | 0.307 ± 0.049 | 0.672 ± 0.040 | 0.318 ± 0.051 |
|  |  | Fixation only | 0.714 ± 0.083 | 0.389 ± 0.112 | 0.714 ± 0.047 | 0.325 ± 0.055 | 0.660 ± 0.041 | 0.298 ± 0.049 |
|  |  | Stimulus only | 0.840 ± 0.035 | 0.420 ± 0.066 | 0.835 ± 0.024 | 0.394 ± 0.053 | 0.716 ± 0.053 | 0.310 ± 0.053 |
|  | MLP | Stimulus + fixation | 0.536 ± 0.042 | 0.198 ± 0.032 | 0.555 ± 0.029 | 0.220 ± 0.017 | 0.544 ± 0.019 | 0.202 ± 0.024 |
|  |  | Fixation only | 0.519 ± 0.066 | 0.188 ± 0.034 | 0.540 ± 0.037 | 0.213 ± 0.020 | 0.575 ± 0.016 | 0.232 ± 0.016 |
|  |  | Stimulus only | 0.540 ± 0.129 | 0.211 ± 0.058 | 0.676 ± 0.076 | 0.341 ± 0.070 | 0.670 ± 0.075 | 0.323 ± 0.074 |

Values are mean ± sample SD. Each fold has 10 held-out realizations (50 pooled). Stimulus-only reports one shared score per fold (five pooled). For MLP, scores were first averaged across three training seeds within each realization or shared forecast.

**Table 4:** VAR-LiNGAM directed-edge recovery by held-out fold and across all five folds. Measured BOLD provides a common baseline for RR-AR, Spectator, and MLP within each fold and HRF condition. Aggregation and SDs follow **Table 3**.

|  |  |  | HRF TTP 4 s |  | HRF TTP 6 s |  | HRF TTP 10 s |  |
| Fold | BOLD source | Forecast input | AUROC | AUPRC | AUROC | AUPRC | AUROC | AUPRC |
|---|---|---|---|---|---|---|---|---|
| 1 | Measured |  | 0.592 ± 0.065 | 0.223 ± 0.056 | 0.610 ± 0.045 | 0.230 ± 0.054 | 0.582 ± 0.049 | 0.202 ± 0.039 |
|  | RR-AR | Stimulus + fixation | 0.542 ± 0.056 | 0.190 ± 0.032 | 0.515 ± 0.057 | 0.190 ± 0.040 | 0.533 ± 0.070 | 0.198 ± 0.070 |
|  |  | Fixation only | 0.532 ± 0.075 | 0.200 ± 0.041 | 0.504 ± 0.086 | 0.190 ± 0.056 | 0.503 ± 0.071 | 0.173 ± 0.041 |
|  |  | Stimulus only | 0.566 | 0.184 | 0.538 | 0.185 | 0.614 | 0.202 |
|  | Spectator | Stimulus + fixation | 0.428 ± 0.019 | 0.199 ± 0.025 | 0.521 ± 0.073 | 0.174 ± 0.036 | 0.430 ± 0.031 | 0.150 ± 0.015 |
|  |  | Fixation only | 0.515 ± 0.101 | 0.219 ± 0.081 | 0.571 ± 0.054 | 0.193 ± 0.028 | 0.526 ± 0.081 | 0.198 ± 0.066 |
|  |  | Stimulus only | 0.543 | 0.191 | 0.636 | 0.227 | 0.541 | 0.232 |
|  | MLP | Stimulus + fixation | 0.504 ± 0.025 | 0.183 ± 0.022 | 0.468 ± 0.026 | 0.187 ± 0.016 | 0.442 ± 0.025 | 0.159 ± 0.024 |
|  |  | Fixation only | 0.446 ± 0.023 | 0.162 ± 0.016 | 0.438 ± 0.028 | 0.150 ± 0.013 | 0.432 ± 0.022 | 0.152 ± 0.012 |
|  |  | Stimulus only | 0.427 | 0.135 | 0.429 | 0.138 | 0.461 | 0.180 |
| 2 | Measured |  | 0.642 ± 0.102 | 0.272 ± 0.088 | 0.600 ± 0.059 | 0.229 ± 0.054 | 0.530 ± 0.066 | 0.186 ± 0.028 |
|  | RR-AR | Stimulus + fixation | 0.533 ± 0.068 | 0.214 ± 0.056 | 0.515 ± 0.097 | 0.226 ± 0.067 | 0.494 ± 0.062 | 0.189 ± 0.045 |
|  |  | Fixation only | 0.605 ± 0.083 | 0.259 ± 0.062 | 0.552 ± 0.073 | 0.186 ± 0.039 | 0.539 ± 0.063 | 0.199 ± 0.058 |
|  |  | Stimulus only | 0.640 | 0.239 | 0.445 | 0.131 | 0.500 | 0.173 |
|  | Spectator | Stimulus + fixation | 0.463 ± 0.073 | 0.173 ± 0.039 | 0.491 ± 0.080 | 0.210 ± 0.050 | 0.465 ± 0.073 | 0.156 ± 0.029 |
|  |  | Fixation only | 0.573 ± 0.065 | 0.215 ± 0.050 | 0.545 ± 0.071 | 0.210 ± 0.049 | 0.561 ± 0.072 | 0.221 ± 0.072 |
|  |  | Stimulus only | 0.635 | 0.197 | 0.590 | 0.183 | 0.489 | 0.152 |
|  | MLP | Stimulus + fixation | 0.470 ± 0.018 | 0.161 ± 0.017 | 0.456 ± 0.031 | 0.168 ± 0.032 | 0.447 ± 0.026 | 0.161 ± 0.011 |
|  |  | Fixation only | 0.498 ± 0.032 | 0.185 ± 0.029 | 0.428 ± 0.026 | 0.150 ± 0.012 | 0.492 ± 0.026 | 0.181 ± 0.020 |
|  |  | Stimulus only | 0.547 | 0.216 | 0.464 | 0.167 | 0.470 | 0.173 |
| 3 | Measured |  | 0.619 ± 0.052 | 0.246 ± 0.063 | 0.594 ± 0.050 | 0.224 ± 0.034 | 0.535 ± 0.071 | 0.190 ± 0.074 |
|  | RR-AR | Stimulus + fixation | 0.530 ± 0.115 | 0.213 ± 0.065 | 0.544 ± 0.068 | 0.188 ± 0.031 | 0.569 ± 0.080 | 0.210 ± 0.064 |
|  |  | Fixation only | 0.568 ± 0.097 | 0.202 ± 0.045 | 0.553 ± 0.078 | 0.211 ± 0.036 | 0.507 ± 0.070 | 0.174 ± 0.038 |
|  |  | Stimulus only | 0.642 | 0.267 | 0.565 | 0.171 | 0.616 | 0.244 |
|  | Spectator | Stimulus + fixation | 0.466 ± 0.060 | 0.192 ± 0.026 | 0.470 ± 0.052 | 0.178 ± 0.050 | 0.452 ± 0.037 | 0.162 ± 0.027 |
|  |  | Fixation only | 0.557 ± 0.072 | 0.219 ± 0.067 | 0.537 ± 0.048 | 0.194 ± 0.048 | 0.520 ± 0.066 | 0.210 ± 0.039 |
|  |  | Stimulus only | 0.548 | 0.159 | 0.584 | 0.185 | 0.479 | 0.173 |
|  | MLP | Stimulus + fixation | 0.450 ± 0.030 | 0.158 ± 0.021 | 0.488 ± 0.033 | 0.183 ± 0.024 | 0.443 ± 0.033 | 0.178 ± 0.026 |
|  |  | Fixation only | 0.457 ± 0.046 | 0.176 ± 0.028 | 0.466 ± 0.035 | 0.153 ± 0.008 | 0.442 ± 0.024 | 0.154 ± 0.013 |
|  |  | Stimulus only | 0.558 | 0.246 | 0.518 | 0.215 | 0.556 | 0.213 |
| 4 | Measured |  | 0.593 ± 0.053 | 0.247 ± 0.054 | 0.578 ± 0.056 | 0.203 ± 0.035 | 0.538 ± 0.046 | 0.183 ± 0.029 |
|  | RR-AR | Stimulus + fixation | 0.556 ± 0.055 | 0.221 ± 0.045 | 0.528 ± 0.051 | 0.190 ± 0.052 | 0.492 ± 0.034 | 0.191 ± 0.018 |
|  |  | Fixation only | 0.509 ± 0.073 | 0.196 ± 0.039 | 0.501 ± 0.043 | 0.170 ± 0.031 | 0.470 ± 0.056 | 0.178 ± 0.055 |
|  |  | Stimulus only | 0.531 | 0.177 | 0.546 | 0.320 | 0.672 | 0.228 |
|  | Spectator | Stimulus + fixation | 0.471 ± 0.025 | 0.190 ± 0.047 | 0.472 ± 0.064 | 0.157 ± 0.036 | 0.469 ± 0.054 | 0.169 ± 0.035 |
|  |  | Fixation only | 0.570 ± 0.061 | 0.245 ± 0.073 | 0.472 ± 0.049 | 0.168 ± 0.039 | 0.523 ± 0.083 | 0.208 ± 0.064 |
|  |  | Stimulus only | 0.455 | 0.145 | 0.458 | 0.167 | 0.432 | 0.143 |
|  | MLP | Stimulus + fixation | 0.443 ± 0.029 | 0.154 ± 0.016 | 0.437 ± 0.024 | 0.148 ± 0.015 | 0.443 ± 0.027 | 0.161 ± 0.020 |
|  |  | Fixation only | 0.414 ± 0.025 | 0.143 ± 0.012 | 0.502 ± 0.027 | 0.187 ± 0.026 | 0.465 ± 0.044 | 0.156 ± 0.016 |
|  |  | Stimulus only | 0.478 | 0.168 | 0.452 | 0.154 | 0.541 | 0.220 |
| 5 | Measured |  | 0.581 ± 0.062 | 0.222 ± 0.042 | 0.559 ± 0.073 | 0.196 ± 0.042 | 0.519 ± 0.046 | 0.170 ± 0.019 |
|  | RR-AR | Stimulus + fixation | 0.557 ± 0.054 | 0.216 ± 0.045 | 0.544 ± 0.074 | 0.208 ± 0.045 | 0.542 ± 0.078 | 0.195 ± 0.038 |
|  |  | Fixation only | 0.560 ± 0.055 | 0.219 ± 0.051 | 0.524 ± 0.049 | 0.226 ± 0.032 | 0.505 ± 0.059 | 0.201 ± 0.059 |
|  |  | Stimulus only | 0.682 | 0.256 | 0.487 | 0.158 | 0.669 | 0.218 |
|  | Spectator | Stimulus + fixation | 0.455 ± 0.053 | 0.166 ± 0.028 | 0.483 ± 0.051 | 0.177 ± 0.033 | 0.467 ± 0.058 | 0.177 ± 0.041 |
|  |  | Fixation only | 0.549 ± 0.091 | 0.211 ± 0.061 | 0.502 ± 0.048 | 0.185 ± 0.046 | 0.564 ± 0.088 | 0.216 ± 0.061 |
|  |  | Stimulus only | 0.525 | 0.156 | 0.651 | 0.234 | 0.473 | 0.145 |
|  | MLP | Stimulus + fixation | 0.460 ± 0.019 | 0.165 ± 0.013 | 0.457 ± 0.031 | 0.166 ± 0.023 | 0.475 ± 0.027 | 0.159 ± 0.013 |
|  |  | Fixation only | 0.425 ± 0.017 | 0.152 ± 0.013 | 0.492 ± 0.043 | 0.177 ± 0.020 | 0.461 ± 0.050 | 0.160 ± 0.029 |
|  |  | Stimulus only | 0.449 | 0.143 | 0.469 | 0.165 | 0.470 | 0.153 |
| All | Measured |  | 0.605 ± 0.070 | 0.242 ± 0.063 | 0.588 ± 0.058 | 0.217 ± 0.045 | 0.541 ± 0.058 | 0.186 ± 0.042 |
|  | RR-AR | Stimulus + fixation | 0.544 ± 0.071 | 0.211 ± 0.049 | 0.529 ± 0.070 | 0.200 ± 0.049 | 0.526 ± 0.071 | 0.197 ± 0.049 |
|  |  | Fixation only | 0.555 ± 0.082 | 0.215 ± 0.052 | 0.527 ± 0.069 | 0.196 ± 0.043 | 0.505 ± 0.066 | 0.185 ± 0.051 |
|  |  | Stimulus only | 0.613 ± 0.062 | 0.224 ± 0.041 | 0.516 ± 0.050 | 0.193 ± 0.074 | 0.614 ± 0.070 | 0.213 ± 0.027 |
|  | Spectator | Stimulus + fixation | 0.457 ± 0.051 | 0.184 ± 0.035 | 0.487 ± 0.065 | 0.179 ± 0.044 | 0.457 ± 0.053 | 0.163 ± 0.031 |
|  |  | Fixation only | 0.553 ± 0.079 | 0.222 ± 0.066 | 0.525 ± 0.063 | 0.190 ± 0.044 | 0.539 ± 0.078 | 0.211 ± 0.060 |
|  |  | Stimulus only | 0.541 ± 0.065 | 0.169 ± 0.023 | 0.584 ± 0.076 | 0.199 ± 0.030 | 0.483 ± 0.039 | 0.169 ± 0.037 |
|  | MLP | Stimulus + fixation | 0.465 ± 0.032 | 0.164 ± 0.020 | 0.461 ± 0.033 | 0.171 ± 0.026 | 0.450 ± 0.030 | 0.164 ± 0.020 |
|  |  | Fixation only | 0.448 ± 0.041 | 0.164 ± 0.025 | 0.465 ± 0.043 | 0.163 ± 0.023 | 0.458 ± 0.040 | 0.161 ± 0.021 |
|  |  | Stimulus only | 0.492 ± 0.059 | 0.182 ± 0.048 | 0.466 ± 0.033 | 0.168 ± 0.029 | 0.499 ± 0.045 | 0.188 ± 0.028 |

**Table 5:** Training settings for the HCP models.

| HCP training stage | Epoch limit | Batch size | Optimizer | Learning rate |
|---|---|---|---|---|
| BrainVista tokenizers | 40 | 64 | AdamW | 3 × 10<sup>−4</sup> |
| BrainVista predictor | 40 | 32 | AdamW | 2 × 10<sup>−4</sup> |
| NeuroWorld dynamics | 50 | 16 | AdamW | 2 × 10<sup>−4</sup> |
| NeuroWorld decoder | 200 | 16 | AdamW | 10<sup>−3</sup> |
| TRIBE v2 | 15 | 8 | Adam | 10<sup>−4</sup> |
| MIRAGE | 15 | 16 | AdamW | 10<sup>−4</sup> |

**Figure 7:**
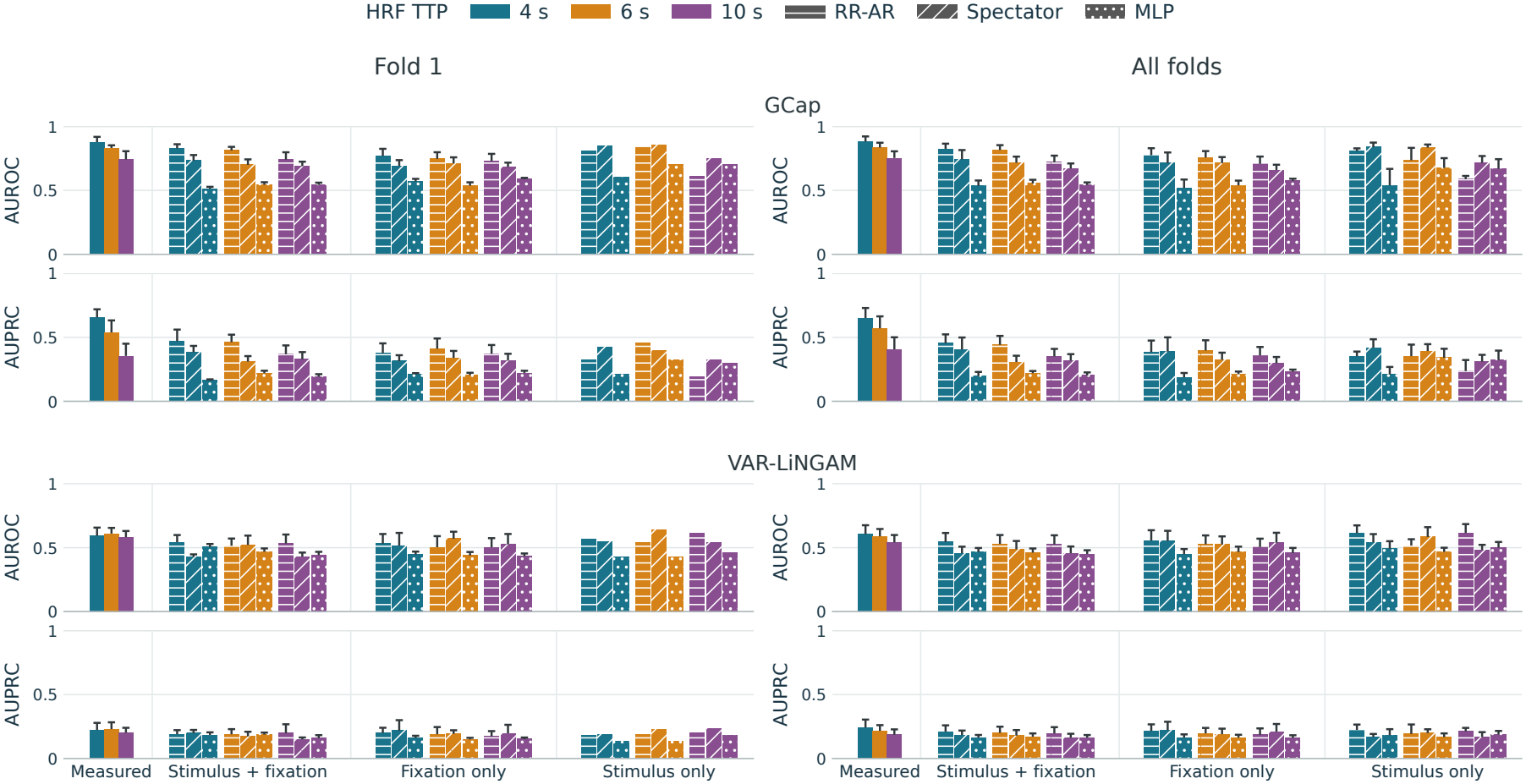
Directed-edge recovery from measured and forecast BOLD. Columns show Fold 1 and all five folds. AUROC and AUPRC are shown for GCap (upper block) and VAR-LiNGAM (lower block). Colors indicate HRF time to peak, and fill patterns identify the forecasting models. Upper whiskers show one sample SD across 10 held-out realizations in Fold 1 or 50 across all folds. For stimulus-only forecasts, pooled whiskers summarize five shared forecasts, one per fold. MLP scores were averaged across three training seeds before aggregation.

**Figure 8:**
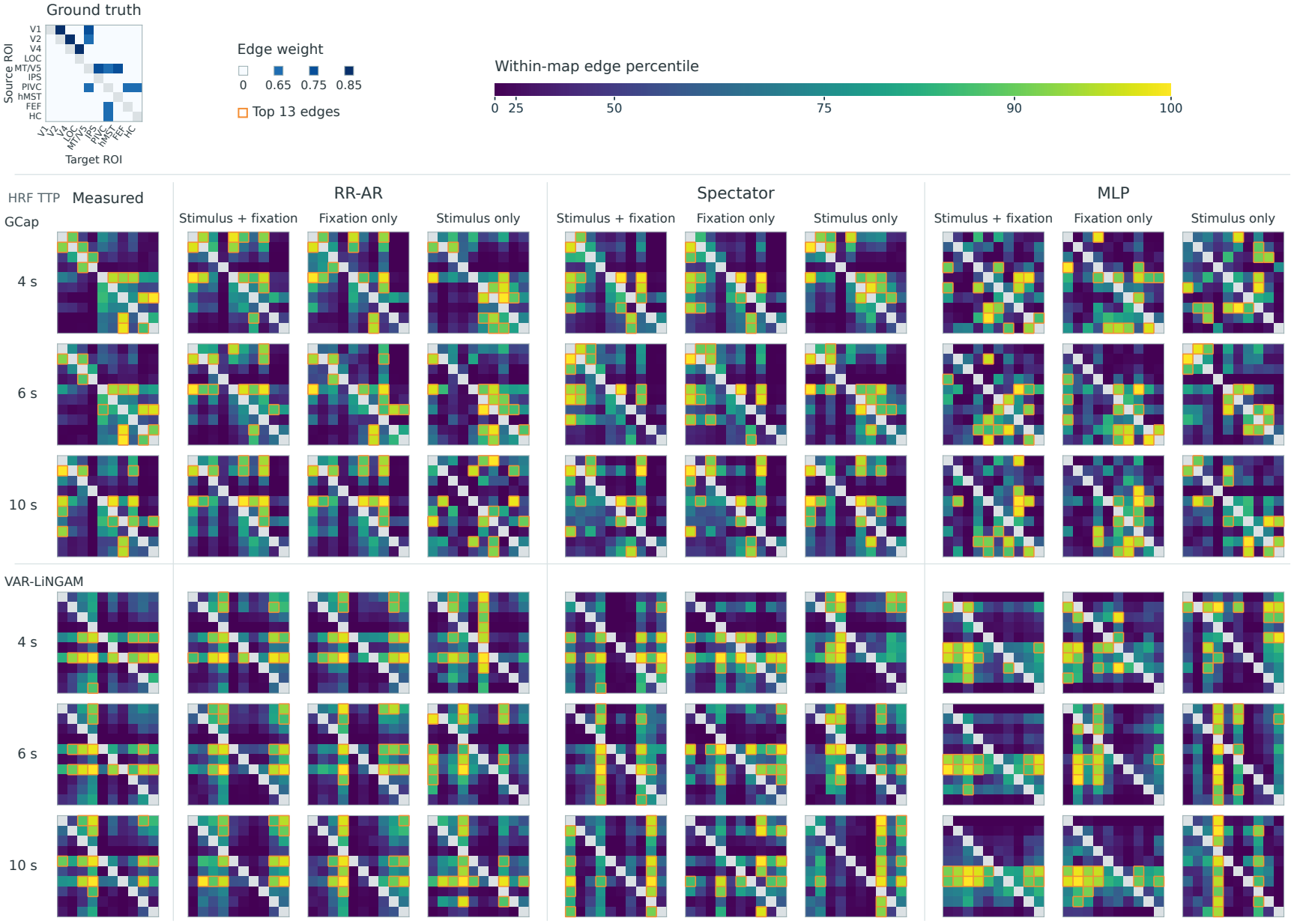
Effective connectivity from measured and forecast BOLD. GCap (top) and VAR-LiNGAM (bottom) maps summarize all five held-out folds at HRF peak times of 4, 6, and 10 s. Colors show within-map percentiles of off-diagonal edge scores on a shared viridis power scale (*γ* = 2.5) to emphasize the highest-ranked edges. Orange outlines mark the 13 highest-scoring directed edges in each map.

## C Forecasting models and implementation

### C.1 Regional forecasts from film and fixation

Let *x_t_* be the visual vector aligned to acquisition *t*, and let *y_t_* contain the regional BOLD values. Ridge-regularized autoregression (RR-AR) predicts all regions jointly,

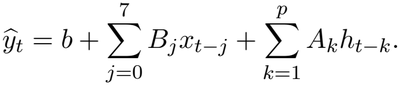

Each position has its own coefficients. A row of *A_k_* can use all regions at lag *k*. Training used measured histories and valid target samples. During forecasting, *h* contained the viewer’s own pre-film observations up to film onset and the model’s predictions thereafter. Each prediction replaced the oldest entry in the history. The control scans in Figure 3A changed only the initial history. The film-only comparator (RR-stim) omitted the history term and used film coefficients refitted by ridge regression.

#### Estimation

Let *X* stack the concatenated input rows, *Y* the corresponding targets and *N* the number of training rows. With *X_c_* and *Y_c_* centered on their training means, the coefficient matrix and unpenalized intercept were

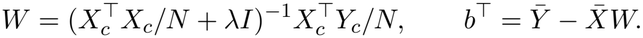

For HCP, *p* = 8 and each visual vector contained 2,816 V-JEPA 2 features. A factorization of the training film Gram matrix represented the eight-position window. No projection was fitted on test viewers. The penalty search covered *λ* ∈ {0.01, 0.1, 1, 10} and the final fit used 0.1. For PCVD, the 15-s fixation occupied *p* = 13 positions. Missing standardized history entries and unavailable film positions were set to zero. The equivalent dual ridge solution used *λ* = 10 and 428 regional outputs. Figure 5 and Figure 6 used different training populations, specified in Appendices D and E, respectively.

### C.2 HCP model adaptations

The comparison used the HCP implementations of Zhao et al. (2026a). The visual RR-AR used the video channels alone alongside BOLD. The multimodal benchmark represented text, audio and video with 6,144, 2,048 and 2,816 features per aligned second. Consequently, the comparison across models includes differences in film representation. Within a model, the film input and fitted parameters stayed fixed across the five scan sources.

#### Nonlinear transitions

The multilayer perceptron (MLP) used one hidden layer with a GELU activation. The gated recurrent unit (GRU) used a recurrent cell followed by a linear regional output layer. Hidden widths were chosen to match the parameter budget of the benchmark linear transition for the corresponding inputs. Both models trained with AdamW, gradient clipping at 5 and learning rates 10^−4^, 3 × 10^−4^ and 10^−3^, with a maximum of 80 epochs. Model selection used validation loss on recursive predictions.

#### NeuroWorld and BrainVista

NeuroWorld (Dong et al., 2026) encoded the seven cortical networks into a joint 256-dimensional state. Four causal transition blocks with eight attention heads combined the state with the projected film features. A shared decoder mapped the resulting state to the 1,000 parcels. BrainVista (Yin et al., 2026) encoded groups of parcels with learned tokenizers. The HCP tokenizers, the video, audio and text principal-component projections and the predictor checkpoint selected on the validation set remained fixed. The selected scan initialized the predictor, and the decoder converted predicted tokens into regional signals.

#### Spectator

The five-volume fast projection released by Wei et al. (2026) mapped eight input volumes to four overlapping fast states. For each latent coordinate, four fitted lag weights predicted the mean fast state over the next 24 volumes. The fast and slow states together formed a 2,048-dimensional state. A linear residual transition combined this state with five aligned samples of contextual film features. Each one-second multimodal vector occupied two consecutive half-second slots in the pretrained causal TRIBE v2 context network. The mean of the two outputs supplied the contextual feature for that second. Context restarted at each clip. The transition used a base penalty of 0.001 with multipliers of 10 for state and 10,000 for film input. Validation selected a penalty of 0.01 for both the lag weights and the shared regional readout.

#### Film-only neural models

The TRIBE v2 encoder trained from scratch used eight Transformer layers of width 1,152 with eight heads. The MIRAGE adaptation (Gokce et al., 2026) used eight layers of width 3,072 with eight heads and a learned gate over feature groups. Both models received cached film features, so each produced the same film-only predictions across scan conditions. For MLP, GRU, NeuroWorld, BrainVista, TRIBE v2 and MIRAGE, scores were averaged over three independent training runs with seeds (0, 1 and 2). RR-AR, RR-stim and the Spectator adaptation each used a deterministic fit. No model fitted parameters to a test viewer. Table 5 summarizes the training settings.

### C.3 Adaptation to the simulated circuit

The full and stimulus-only settings used the current scalar drive at each second. Full RR-AR and MLP also used 15 observed pre-onset samples from each of the 10 regions and then fed back their own predictions. In their stimulus-only fits, both models mapped the current drive directly to regional BOLD. RR-AR used single-step ridge fits, with the penalty chosen by validation error over the 30-second forecast. For the EC analysis, RR-AR instead used the validation-selected stimulus windows described in Appendix B.3.

The MLP used 9 hidden units in both settings and minimized mean squared error across the 30 forecast steps. AdamW used weight decay 10^−4^ and gradient clipping at 5. The initial learning-rate grid was 0.0001, 0.0003, 0.001, 0.004, 0.012, 0.036 and 0.1. The search extended outward when the best rate lay on a boundary. Seed 0 determined the rate on validation. Each of three seeds contributed its best validation checkpoint. Training used a patience of 35 epochs, with the initial 600-epoch budget extended to 2,400 for selected fits still improving near that limit.

In the simulated circuit, Spectator used a ridge map from five consecutive 10-region observations to the next observation in place of the HCP projection. The 15-s history yielded 11 overlapping fast states. The target for the slow component was the mean of the next 24 fast states. The joint state had dimension 20. The full forecast initialized this state from observed BOLD. For its stimulus-only forecast, Spectator initialized the state by encoding 15 zero-valued samples. Both states evolved under the known drive. The transition fit used state increments as targets, and the readout fit used predicted trajectories as inputs. Candidate penalties for the projection, lag weights, transition and readout were 0, 10^−9^, 10^−7^, 10^−5^, 10^−3^, 0.1, 1, 10, 100, 10^3^, 10^4^. Validation selected the projection and lag penalties first, followed by the transition and readout penalties jointly.

For the fixation-only comparison, we fitted each model separately and initialized its forecast with the 15 seconds of observed pre-stimulus BOLD. RR-AR used only BOLD history as a predictor. For MLP and Spectator, we set the stimulus input to zero throughout training, validation and testing.

### C.4 Whole-cortex FC across HCP forecasting models

RR-AR most closely reproduced the group-average FC pattern (*r* = 0.827), followed by GRU (0.793) and MLP (0.787). The film-only RR-stim model also recovered much of the average pattern (*r* = 0.752), but showed little variation in connectivity across viewers (upper triangles in Figure 9).

**Figure 9:**
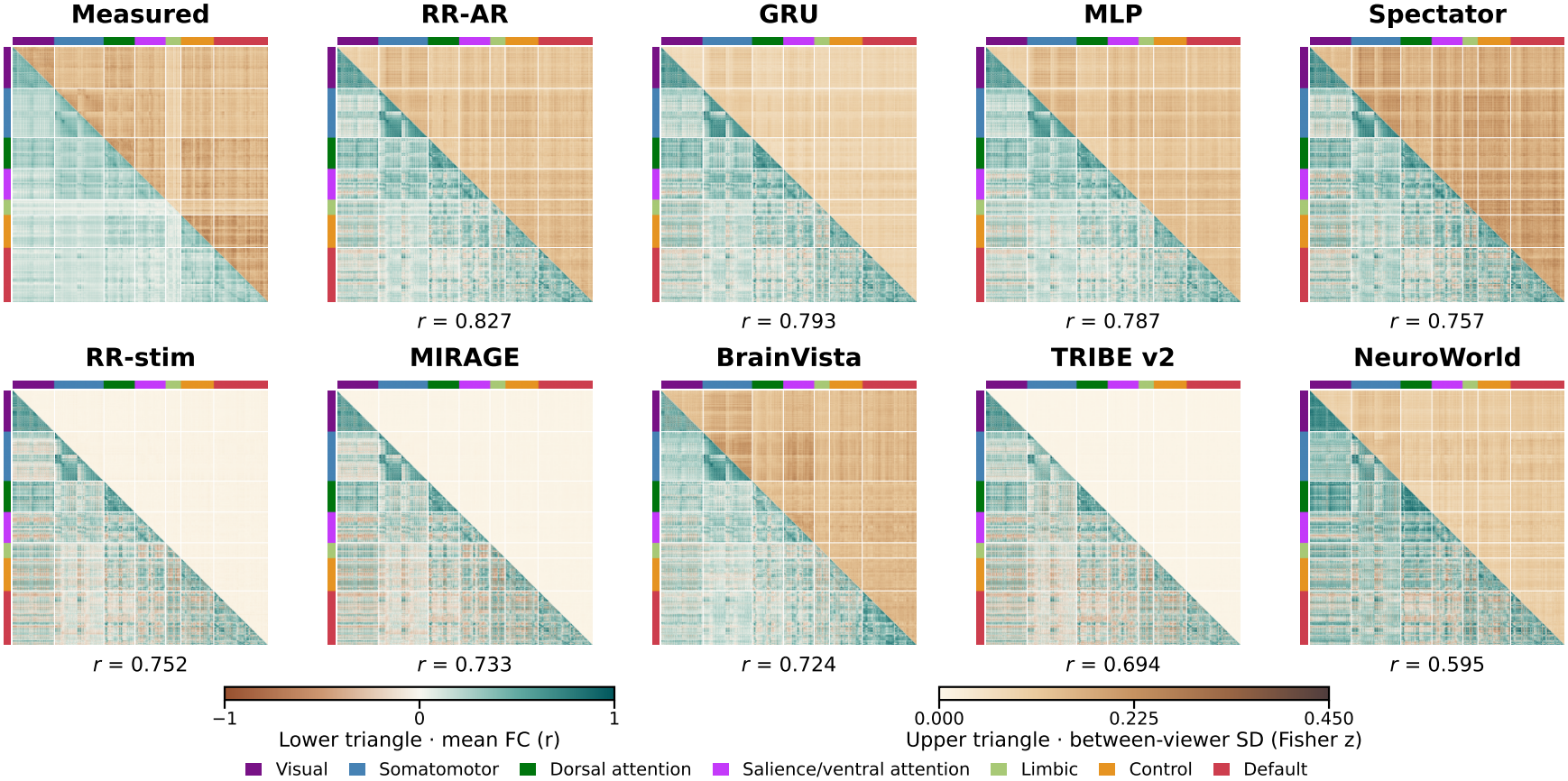
Whole-cortex FC from measured and forecast HCP responses. Maps use the first 60 s of 17 viewings per test participant. Below the diagonal, edge correlations were averaged on the Fisher-*z* scale across viewings within each participant, then across 32 participants, and back-transformed. Above the diagonal, colors show between-participant SD on the Fisher-*z* scale. Each *r* compares forecast and measured group-mean maps across 499,500 unique edges. For models trained with three seeds, maps and correlations were averaged across seeds.

## D Calculation of the PCVD connectivity maps and group measures

### D.1 Participants and connectivity maps

#### Forecasts and participants

RR-AR used the current and seven preceding film feature vectors together with each viewer’s 15-second pre-film fixation to recursively forecast regional BOLD. For Figure 5A, training included 30 HC and 31 SA participants, and testing included seven HC and seven SA participants, yielding 280 test viewings. Panels B–C compared measured and predicted scores across all 44 HC and 45 SA participants. The 61 training participants received out-of-fold forecasts from three fits trained on 40, 41 and 41 other participants. Validation and test participants, each set containing seven HC and seven SA, received forecasts from the model fitted on all 61 training participants. Diagnoses were used for subsequent group comparisons. Paired measured and predicted scores used the same eligible films and frames.

#### Functional connectivity maps

FC analyses used nested sets of 14 core vestibular, 26 core and extended vestibular, and 54 visual–vestibular regions. Let 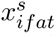 denote the signal from source *s* (measured or predicted), participant *i*, film *f*, region *a* and on-screen frame *t*.

Within-film Pearson correlations required at least four common valid frames per region pair:

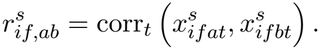

For each participant and connection, correlations were Fisher-transformed and averaged across eligible films *F_i,ab_*:

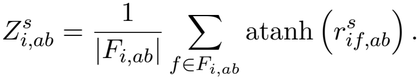

Participants were weighted equally within diagnostic group *G*, followed by back-transformation:

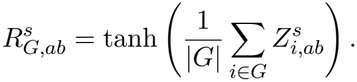

Figure 5A used the seven held-out participants in each group. For each source, the group-contrast map was 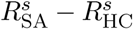. Pearson correlations compared measured and predicted maps across unique off-diagonal connections, including 1,431 connections for the 54-region maps. Within-map percentile ranks were used only for display; map agreement was calculated from the underlying values.

#### Effective connectivity maps

GCap estimated directed EC among the 54 regions. Of 280 test viewings, 270 contained a segment with at least 11 consecutive valid frames. We split each viewing at any frame missing a measured or forecast value in any of the 54 regions. Each of the 270 eligible viewings contributed one uninterrupted segment, with identical frames for both sources. GCap (Appendix B.3) used up to ten source samples: the current frame and nine preceding frames (up to 10.8 s earlier at a 1.2-s sampling interval). BIC selected nonnegative FIR filters with up to ten taps, without restricting filter order by segment length. Underdetermined fits were permitted. Zero-residual fits yielded a BIC of −∞ and, for nonzero-order filters, nonfinite capacity estimates. Zero-order filters received zero capacity. For a segment of *T* frames, all candidate orders used the same *T* − 9 target samples, from frame 10 through frame *T*. For each directed connection, we retained viewings with finite scores in both sources, averaged scores across films within participants, and then averaged the seven participant maps within each diagnostic group. GCap scores were not Fisher-transformed. For each source, we subtracted the HC map from the SA map. Pearson correlations compared measured and predicted group maps and group-contrast maps across 2,862 directed connections before conversion to display ranks.

### D.2 Network and individual-connection comparisons

FC group comparisons used 1,327 complete viewings, each containing all 25 on-screen frames (approximately 30 seconds). Participant-level FC scores remained in Fisher-*z* units. Mean vestibular FC was

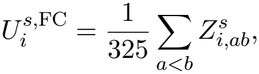

where the sum includes all 325 unique connections among the 26 vestibular regions. Mean vestibular EC averaged the 650 directed off-diagonal connections among these regions.

Two-sided Welch tests compared HC and SA on mean FC and individual FC connections. We ranked the 325 FC connections separately in recordings and forecasts by their two-sided Welch *p* values. Figure 5B shows the first-ranked connection from each source; both selected connections were also evaluated in the other source. Multiplicity correction included all 325 connections. For EC, we used the same 1,327 complete viewings, averaged each directed edge across films within each participant, and compared the 45 SA and 44 HC participants using two-sided Welch tests on mean vestibular EC and on each directed edge. We ranked the 650 directed edges separately in recordings and forecasts by their two-sided Welch *p* values. Figure 5B shows the first-ranked edge from each source. We also examined the rank of each selected edge in the other source.

To assess whether forecasts changed an FC group effect, we first calculated each participant’s forecast-minus-measured score and then compared these paired changes between SA and HC. We obtained 95% percentile confidence intervals from 6,000 participant-level bootstrap resamples within diagnosis. As a sensitivity analysis, including partial films with at least ten valid frames reduced the forecast mean-FC group difference to 0.037 Fisher *z* (*p* = 0.224).

### D.3 Connectivity profiles and same-diagnosis neighbors

#### FC and regional-variability profiles

This analysis used 1,740 viewings with at least ten valid frames. Each viewing contributed 1,431 Fisher-transformed FC values among the 54 regions and 54 regional log temporal standard deviations. For both sources, each regional signal was scaled using its training reference mean and standard deviation. For a scaled signal *v_t_* with *n* valid frames, the variability feature was

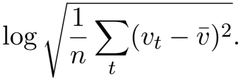

The resulting 1,485-element vectors were averaged within each combination of film list and condition. The four combinations—two film lists crossed with provocative and neutral conditions—were then weighted equally to form each participant’s profile 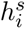.

Feature means *µ_k_* and standard deviations *σ_k_* were estimated from the measured profiles of the 61 training participants and applied to both sources. Within each source, standardized profiles and Euclidean distances were

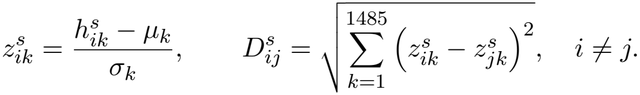

#### Neighborhood tests

Each participant’s five nearest other participants defined a directed neighbor graph with 89 × 5 = 445 links. We counted links connecting participants with the same diagnosis; mutual neighbors contributed two links. The expected count under random reassignment of 44 HC and 45 SA labels was 220. Keeping each graph fixed, we shuffled diagnosis labels 9,999 times while preserving group sizes. If *K* permutations produced at least as many same-diagnosis links as observed, the one-sided permutation *p* value was (1 + *K*)*/*10,000.

An additional FC analysis adjusted each profile feature for the participant’s mean FC and mean log variability. Regression coefficients were fitted using measured training participants and applied to both measured and predicted profiles before recomputing distances, neighbors and permutation tests.

#### EC and regional-variability profiles

For the neighborhood analysis, 1,671 viewings had paired measured and forecast data with at least 11 consecutive valid frames. Within a film, we averaged each directed EC score across segments with finite scores in both sources, weighting each segment by its *T* −9 target samples. Each viewing contributed 2,862 EC scores and 54 regional variability features. For each region and source, we pooled the eligible frames and took the natural logarithm of the temporal standard deviation (divisor *n*). Within each participant, we averaged these features across films in each of the four film-list-by-condition combinations and weighted the four combinations equally. We standardized both sources using feature means and standard deviations from measured profiles of the 61 training participants. As for FC, Euclidean distance defined each participant’s five nearest neighbors. We kept the graph fixed and permuted the diagnosis labels 9,999 times, preserving group sizes, to obtain a one-sided *p* value for the same-diagnosis link count.

### D.4 Activation contrasts and multiple comparisons

#### Supplementary activation contrasts

The FC summary-test family also included four provocative-minus-neutral activation contrasts: right and left peak sets, right insula and right inferior frontal gyrus. The peak sets combined 5-mm spheres centered on the nine right-hemisphere and seven left-hemisphere peaks reported by Allen et al. (2021), counting overlapping voxels once. The individual insular and inferior frontal peaks were at MNI coordinates (46, 10, −2) and (58, 14, 12) mm, respectively.

Measured signals were expressed relative to each participant’s valid run mean in percent, with motion and slow drift removed while retaining task responses. Four additional ridge outputs forecast these regions using the same training observations as RR-AR and a ridge penalty of 10; the original regional forecasts continued to supply recurrent inputs. Using the 1,740 viewings with at least ten shared valid frames, we averaged responses within films, then across films within each condition. The participant-level contrast was the provocative mean minus the neutral mean and was compared between groups using a two-sided Welch test.

#### Multiple comparisons

Benjamini–Hochberg correction was applied separately to measured and predicted data. FC edge tests formed one family of 325 comparisons, and EC edge tests formed a separate family of 650 comparisons. The seven FC summary tests formed another family: mean vestibular FC, the original and adjusted neighborhood tests, and the four supplementary activation contrasts. Mean vestibular EC and the EC same-diagnosis neighbor count formed a two-test family. We applied Benjamini–Hochberg correction to these two *p* values separately for recordings and forecasts.

### D.5 Overlap between measured and forecast connectivity rankings

To assess how well RR-AR preserved the connectivity differences between SA and HC, we asked how many of the connections that distinguished the groups most strongly in recordings also ranked highly in forecasts and showed the same direction of group difference. For FC and EC separately, we ranked connections in each source by the two-sided Welch *p* value for the SA–HC difference (Figure 5B) and retained the 20% with the smallest *p* values. For EC, a match required the same source and target regions in the same order.

Of the 65 FC connections ranked in the top 20% in recordings, 17 also ranked in the top 20% in forecasts. For 11 of these 17, the same group had higher mean FC in both sources. For the other six, the group with higher mean FC in recordings had lower mean FC in forecasts. For EC, 31 of 130 connections overlapped. The same group had higher mean EC in both sources for 13 of those connections, and the group ordering reversed for the other 18.

Right inferior parietal area PF stood out among the shared connections (Table 6). All eight shared FC connections involving right PF were stronger in SA than HC in both recordings and forecasts. They linked PF to bilateral PFcm and posterior insular cortex, right OP2, and right somatosensory regions. Five shared EC connections originating in right PF also had higher scores in SA in both sources. This parietal and vestibular distribution is consistent with earlier observations of altered responses to visual motion in vestibular and adjacent multisensory cortex after concussion (Allen et al., 2021).

**Table 6:**
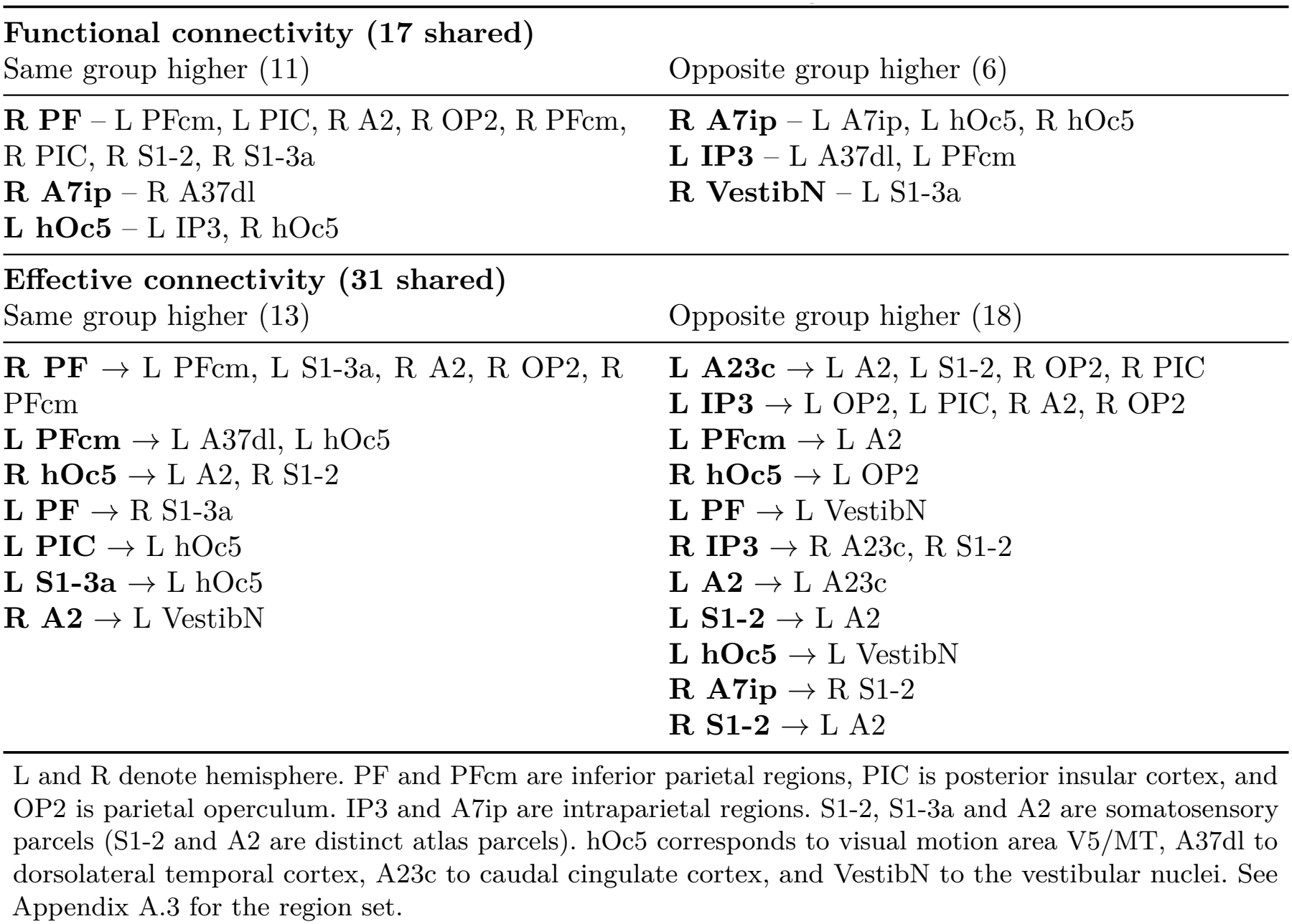
Connections in the top 20% of both the measured and forecast rankings, grouped by whether the same group had higher mean connectivity in both sources. Dashes denote undirected FC and arrows denote EC from source to target.

| **Functional connectivity (17 shared)** |  |
| Same group higher (11) | Opposite group higher (6) |
|---|---|
| **R PF** – L PFcm, L PIC, R A2, R OP2, R PFcm, R PIC, R S1-2, R S1-3a<br>**R A7ip** – R A37dl<br>**L hOc5** – L IP3, R hOc5 | **R A7ip** – L A7ip, L hOc5, R hOc5<br>**L IP3** – L A37dl, L PFcm<br>**R VestibN** – L S1-3a |
| **Effective connectivity (31 shared)** |  |
| Same group higher (13) | Opposite group higher (18) |
| **R PF** → L PFcm, L S1-3a, R A2, R OP2, R PFcm<br>**L PFcm** → L A37dl, L hOc5<br>**R hOc5** → L A2, R S1-2<br>**L PF** → R S1-3a<br>**L PIC** → L hOc5<br>**L S1-3a** → L hOc5<br>**R A2** → L VestibN | **L A23c** → L A2, L S1-2, R OP2, R PIC<br>**L IP3** → L OP2, L PIC, R A2, R OP2<br>**L PFcm** → L A2<br>**R hOc5** → L OP2<br>**L PF** → L VestibN<br>**R IP3** → R A23c, R S1-2<br>**L A2** → L A23c<br>**L S1-2** → L A2<br>**L hOc5** → L VestibN<br>**R A7ip** → R S1-2<br>**R S1-2** → L A2 |

L and R denote hemisphere. PF and PFcm are inferior parietal regions, PIC is posterior insular cortex, and OP2 is parietal operculum. IP3 and A7ip are intraparietal regions. S1-2, S1-3a and A2 are somatosensory parcels (S1-2 and A2 are distinct atlas parcels). hOc5 corresponds to visual motion area V5/MT, A37dl to dorsolateral temporal cortex, A23c to caudal cingulate cortex, and VestibN to the vestibular nuclei. See Appendix A.3 for the region set.

### D.6 Shared fluctuations and the amplified group difference in forecast mean FC

#### The larger patient–control difference in forecast vestibular connectivity nearly disappeared when the fluctuation carried forward from fixation was rescaled to the same amplitude across viewings

The original group difference is shown in Figure 5B. This exploratory analysis used the same 1,327 complete viewings by 44 controls and 45 patients, with the original participant-held-out forecasts and 25 frames per viewing (Appendix D). We averaged Fisher-transformed correlations across the 325 pairs of vestibular regions and across films within each person. The increase from measured to forecast connectivity was 0.283 in controls and 0.361 in patients. We used the difference between these increases to distinguish a change in the group contrast from an overall rise in connectivity.

#### Isolating the contribution of fixation

For each viewing, we repeated the linear recursion in Appendix C with the initial standardized BOLD history set to zero. The film inputs, coefficients and intercept stayed fixed. Subtracting this trajectory from the original forecast isolated the contribution of the viewer’s initial scan. We divided each region’s contribution by its training standard deviation and averaged over the 428 regions at each frame. The resulting time course *g* was specific to that viewer and film. Here, shared refers to regions within a viewing.

#### Comparing the same fluctuation in both sources

For each of the 26 vestibular regions, we projected the measured and forecast time series separately onto the same *g*.

With both *g* and the regional series *x* centered over time, we computed

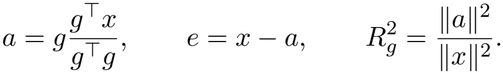

We averaged the temporal standard deviations of *a* and *e* and the variance fraction 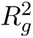 over regions, then films within each person, then people within each group. Table 7 shows that both components were smaller in forecasts. The patient excess in residual amplitude fell from 0.150 to 0.004 training standard deviations, while the aligned component remained larger in patients. The patient–control difference in aligned variance fraction widened by 5.42 percentage points (95% interval 1.36 to 9.49).

**Table 7:** Fluctuations and mean connectivity in the 26 vestibular regions. Amplitudes are temporal standard deviations in training units. Each variance fraction was calculated before averaging.

|  | Measured fMRI |  | Forecast fMRI |  |
|  | HC | SA | HC | SA |
|---|---|---|---|---|
| Aligned amplitude | 0.217 | 0.279 | 0.095 | 0.119 |
| Residual amplitude | 0.656 | 0.806 | 0.104 | 0.109 |
| Aligned variance fraction | 13.3% | 13.9% | 38.2% | 44.2% |
| Mean connectivity (Fisher *z*) | 0.381 | 0.386 | 0.663 | 0.747 |

#### Returning to the group contrast

For each viewing, we calculated the temporal standard deviation *s_g_* of the shared fixation waveform *g*(*t*). To obtain a common target *s*_∗_, we averaged *s_g_* across films within each participant and then across participants. For each region *r*, we replaced its centered, standardized forecast *x_r_*(*t*) with *x_r_*(*t*) − *g*(*t*) + (*s*_∗_*/s_g_*)*g*(*t*) and recomputed FC from the adjusted time series. This change left mean connectivity high in both groups (0.709 in each, rounded), while the SA-minus-HC gap fell from 0.0841 to −0.0004. Across all 54 visual and vestibular regions the gap fell from 0.1017 to 0.0345.

As a separate check, we recomputed connectivity using *e* in both sources. The excess increase in patients fell from 0.079 to −0.010 in the 26 regions, a paired reduction of 0.089 (95% interval 0.023 to 0.159). Repeating the projection with each of the 24 nonzero circular shifts of *g* gave a mean reduction of −0.001. Intervals are unadjusted percentiles from 4,000 paired bootstrap samples of participants within diagnosis, holding the fitted models fixed.

#### Why a point forecast can change connectivity

Let *Z* denote the film features and BOLD history available for one prediction and *Y* the next regional signal. For any point prediction *f* (*Z*),

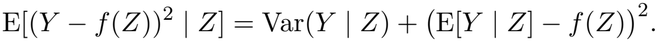

Squared error favors the conditional mean. A fluctuation with unpredictable sign contributes to conditional variance even when a predictor estimates that mean exactly. RR-AR approximates the mean with a regularized linear function and propagates its predictions without sampling new deviations. A fluctuation carried forward from fixation can therefore account for a larger fraction of forecast variance as other fluctuations shrink. The loss alone does not imply a larger increase in patients. That asymmetry depends on the relative amplitudes in Table 7. Activity orthogonal to *g* can still be predictable from the film. These comparisons neither identify its physiological origin nor isolate the separate effects of regularization, linearity and recursive prediction.

## E Symptom prediction methods and results

### E.1 Patient splits and classifier inputs

All symptom classifiers, including the film-only model, used the same 788 viewings of 20 films from 45 subacute patients (Appendix A.2). For a fixation correlation to be estimable, at least one region pair had to share three or more valid time points with sufficient variation in both signals. Five patient-level splits (seeds 31371–31375) each assigned 31 patients to model development and 14 to the test set. The 31 patients formed five groups of 7, 6, 6, 6 and 6. Each group served once as the validation set, with the other four groups forming the training set. The pooled validation predictions determined the settings for each classifier before refitting on all 31 patients. Test sets could overlap across splits. Within each split, all comparisons used the same patients and viewings.

#### Brain features

RR-AR was fitted on 30 healthy controls and received each patient’s own 15-s fixation and the upcoming film. The whole-brain forecast covered the 428 EAGLE atlas regions that passed the training-set autocorrelation criterion (Appendix A.2). The visual–vestibular forecast used 54 of those regions. Each region contributed three mean forecasts over positions 1–9, 10–18 and 19–28, restricted to the scheduled film duration, and one standard deviation over the whole viewing. Measured viewing fMRI served as an offline comparison. Direct fixation features from the 54 regions comprised the means of available values at positions 1–4, 5–8 and 9–13 and the standard deviation across valid positions. Training-set means replaced missing fixation features.

#### Combining inputs

For a film model, let *K_F_* be the Gram matrix of unit-length film embeddings, and let *K_P_* and *K_V_* be linear kernels of fixation and viewing features, respectively. Each brain kernel was centered on the training set and divided by the mean of its training diagonal. For *K* = *K_F_* + *aK_P_* + *bK_V_*, the three class probabilities for a new viewing with kernel row *k* were

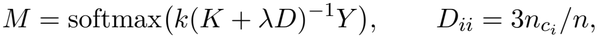

where *Y* contains one-hot change labels and *n_cᵢ_* counts training viewings in the class of viewing *i* among *n* training viewings. Absent brain inputs had zero weight. The search considered *a, b* ∈ {0, 0.25, 1, 4} for available inputs and *λ* ∈ {0.1, 1, 10}. The fixation-only comparator omitted the film embedding.

#### Film-type reference

Each training viewing was classified by film type *t* (provocative or neutral) and change *c* from the preceding symptom rating (decrease, no change or increase). Let *n_tc_* count viewings with that combination and *N_c_* = ∑*_t_ n_tc_* be the total count for change *c*. The smoothed fraction *p_tc_*, the frequency-adjusted count *w_tc_* and the reference score *R_c_* for a film of type *t* are

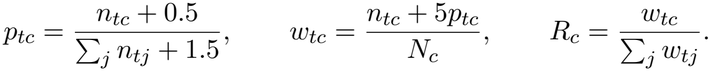

Both sums over *j* run over the three possible changes. All classifiers use the same reference for a given film type within each training set. The first search gave *M* and *R* equal weight to select the kernel settings. With those settings fixed, the second search varied *α* in *αM* + (1 − *α*)*R* from 0 to 1 in steps of 0.01. Both searches maximized validation balanced accuracy, with lower log loss breaking ties.

### E.2 Earlier ratings and classifier scoring

The history branch used only the patient’s ratings after earlier films. The inputs excluded patient identity, the current and later reports, and the session baseline as a separate predictor. The latest-rating model encoded the last reported severity grade using five indicator variables. The full-history model added the proportions of prior ratings at each of the five grades, the proportions of prior changes that were lower, unchanged or higher, and log(1 + *n*) for *n* available earlier ratings. Change proportions used only earlier viewings with paired grades. Standardization of the five or 14 features took place separately within each training fold. A class-balanced multinomial logistic regression then used these features from patients with available histories. For each input setting, the final prediction combined the base probabilities *P* and history probabilities *H* as (1 − *w*)*P* + *wH*. Inner validation selected the inverse regularization strength from 10^−5^, 10^−4^*, . . .,* 10^4^ and *w* from 0 to 1 in steps of 0.05. If no symptom rating from an earlier film was available, we used the base-model prediction *P* without the rating-history component. The latest-rating and full-history models were selected separately.

#### Scoring

In split *s*, let *N_s,c_* count test viewings with observed change *c* and *T_s,c_* count correct predictions among them. Recall was *r_s,c_* = *T_s,c_/N_s,c_*. Balanced accuracy was 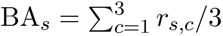. The reported percentage was 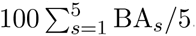, with the same averaging across splits for each class recall. Higher values indicate more correct predictions. The same patient could contribute to more than one test set.

### E.3 Film, rating history and the added value of fMRI

#### Film features helped distinguish improvement and worsening, and adding the patient’s earlier ratings improved discrimination for all three outcomes. Adding regional activity or connectivity from forecast or measured fMRI gave little consistent benefit beyond the film features

Each viewing contributed one outcome: improvement, no change or worsening. Each ROC curve compares one outcome with the other two. At each threshold *t*, we counted true positives (TP), false negatives (FN), false positives (FP) and true negatives (TN) for the outcome of interest. Sensitivity was TP*/*(TP + FN) and the false positive rate was FP*/*(FP + TN). For outcome *c*, AUC is the probability that a positive viewing receives a higher score for *c* than a negative viewing, with half credit for ties. Balanced accuracy (BA) is the mean of the three recalls when the highest-scoring class is selected. We calculated each score separately on the five test sets (246, 246, 257, 236 and 251 viewings) and averaged the five values equally. For the curves we averaged sensitivity at a common false positive rate. The test sets overlap across splits.

#### Earlier ratings improved symptom prediction more than any imaging addition, and adding forecast or measured EC to film and full rating history did not improve balanced accuracy

In Table 8, the film-only model reached 48.34% balanced accuracy, rising to 51.49% with the latest rating and 67.34% with the full history. Full history also summarizes earlier grades, changes and the number of ratings. Test patients were new to each split’s training set and all 20 films were familiar. Read across a row to see what forecast or measured fMRI adds to the same baseline, using regional activity, functional connectivity (FC) or effective connectivity (EC). Figure 10 gives class-specific ROC curves and AUCs.

**Figure 10:**
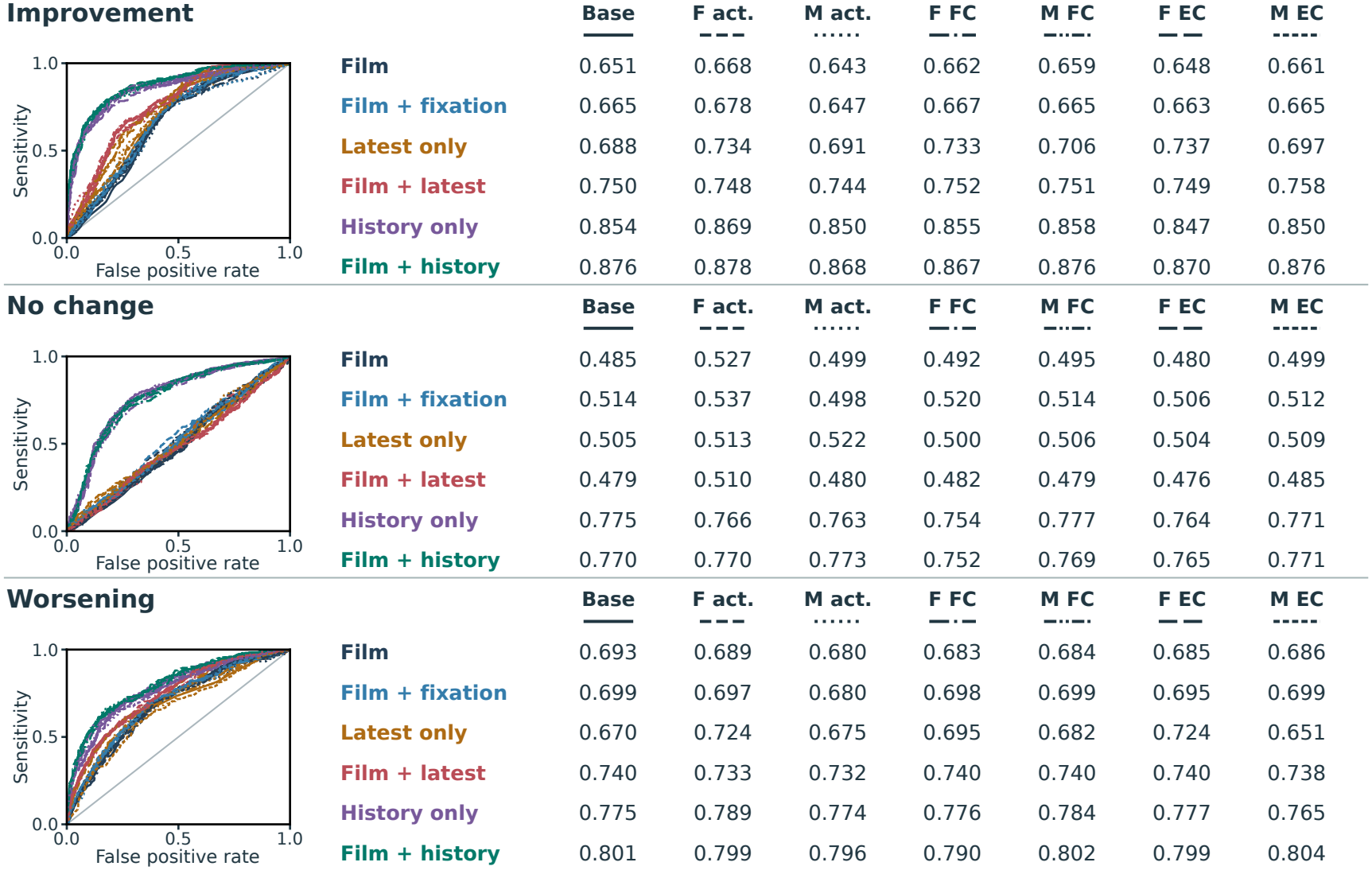
ROC curves and mean AUC for all 42 film, fixation and rating settings. Color identifies the baseline and line style identifies the imaging addition. F and M denote forecast and measured features. Regional activity (act.) uses 428 regions. FC uses 1,431 region pairs and EC uses 2,862 directed connections among 54 regions.

**Table 8:** Mean balanced accuracy (%) across five patient splits. Read across each row to compare six imaging additions with the same baseline.

|  |  | Regional activity |  | FC |  | EC |  |
| Input | Baseline | Forecast | Measured | Forecast | Measured | Forecast | Measured |
|---|---|---|---|---|---|---|---|
| Film | 48.34 | 48.34 | 47.33 | 48.22 | 48.34 | 48.34 | 48.07 |
| Film + fixation | 47.04 | 47.89 | 46.84 | 47.04 | 47.04 | 47.08 | 47.08 |
| Latest only | 50.96 | 50.74 | 47.68 | 50.33 | 51.50 | 52.86 | 49.87 |
| Film + latest | 51.49 | 51.71 | 50.30 | 51.32 | 51.44 | 50.79 | 51.87 |
| History only | 65.21 | 67.01 | 64.02 | 64.02 | 65.63 | 65.40 | 65.39 |
| Film + history | 67.34 | 67.05 | 67.99 | 66.32 | 67.17 | 67.27 | 67.16 |

For each viewing, we computed all pairwise Pearson correlations among 54 regional time courses over valid frames (54 × 53*/*2 = 1,431 connections). We did this separately for RR-AR forecasts and recordings. Only forecasts were available before playback. For film and film plus fixation, we kept the baseline settings and selected the weight of the centered, normalized FC kernel in five patient-level validation folds. For rating-based baselines, the folds selected FC regularization and the weight on the FC classifier’s probabilities. For EC, we applied the same selection procedure to EC estimates computed with GCap from runs of at least 11 consecutive valid frames. All 788 viewings had forecast EC and 751 had measured EC. Unavailable EC features were set to zero. With film and full rating history, balanced accuracy was 67.34% at baseline, 67.27% with forecast EC and 67.16% with measured EC. Adding measured FC to the film-only model left balanced accuracy unchanged in all five splits. Forecast FC changed it in only one (Table 9).

**Table 9:** Film-only balanced accuracy (%) and the effect of adding FC or EC in each patient split. Weights were selected on validation patients. A zero weight recovers the film-only model.

|  |  | Forecast FC |  | Measured FC |  | Forecast EC |  | Measured EC |  |
| Split | Film | BA | Weight | BA | Weight | BA | Weight | BA | Weight |
|---|---|---|---|---|---|---|---|---|---|
| 1 | 45.93 | 45.93 | 100 | 45.93 | 0 | 45.93 | 10<sup>6</sup> | 45.93 | 100 |
| 2 | 52.72 | 52.72 | 0 | 52.72 | 0 | 52.72 | 0.001 | 52.72 | 0 |
| 3 | 50.40 | 50.40 | 0 | 50.40 | 0 | 50.40 | 0 | 50.40 | 0 |
| 4 | 47.35 | 46.77 | 0.001 | 47.35 | 0 | 47.35 | 0 | 47.35 | 0 |
| 5 | 45.30 | 45.30 | 1 | 45.30 | 1 | 45.30 | 0.1 | 43.94 | 10 |

#### Across all nine input settings, the full rating history gave higher balanced accuracy than the latest rating alone

Table 10 gives mean balanced accuracy (%) with no earlier patient rating, the latest rating or the full history. Fixation denotes a direct classifier input. Every forecast also used fixation to initialize RR-AR. The matched history analysis below used measured fMRI only for the 54-region set.

**Table 10:** Balanced accuracy (%) by classifier input and rating history.

| Classifier inputs | None | Latest | Full history |
|---|---|---|---|
| Film | 48.34 | 51.49 | 67.34 |
| Film + forecast (428) | 48.34 | 51.71 | 67.05 |
| Film + forecast (54) | 48.33 | 52.99 | 67.81 |
| Film + measured (54) | 48.42 | 49.84 | 66.49 |
| Film + fixation | 47.04 | 51.25 | 66.72 |
| Film + fixation + forecast (428) | 47.89 | 52.87 | 68.49 |
| Film + fixation + forecast (54) | 46.70 | 51.49 | 67.93 |
| Film + fixation + measured (54) | 47.65 | 50.05 | 67.22 |
| Fixation | 47.22 | 50.73 | 66.23 |

### E.4 Film motion features and fMRI region count

**Balanced accuracy varied by less than half a percentage point across the three film representations, and using 54 rather than 428 brain regions gave no consistent advantage.** Table 11 varies film features within each level of rating history. Table 12 varies region count within each fMRI input setting. Figure 11 gives class-specific ROC curves for both comparisons.

**Figure 11:**
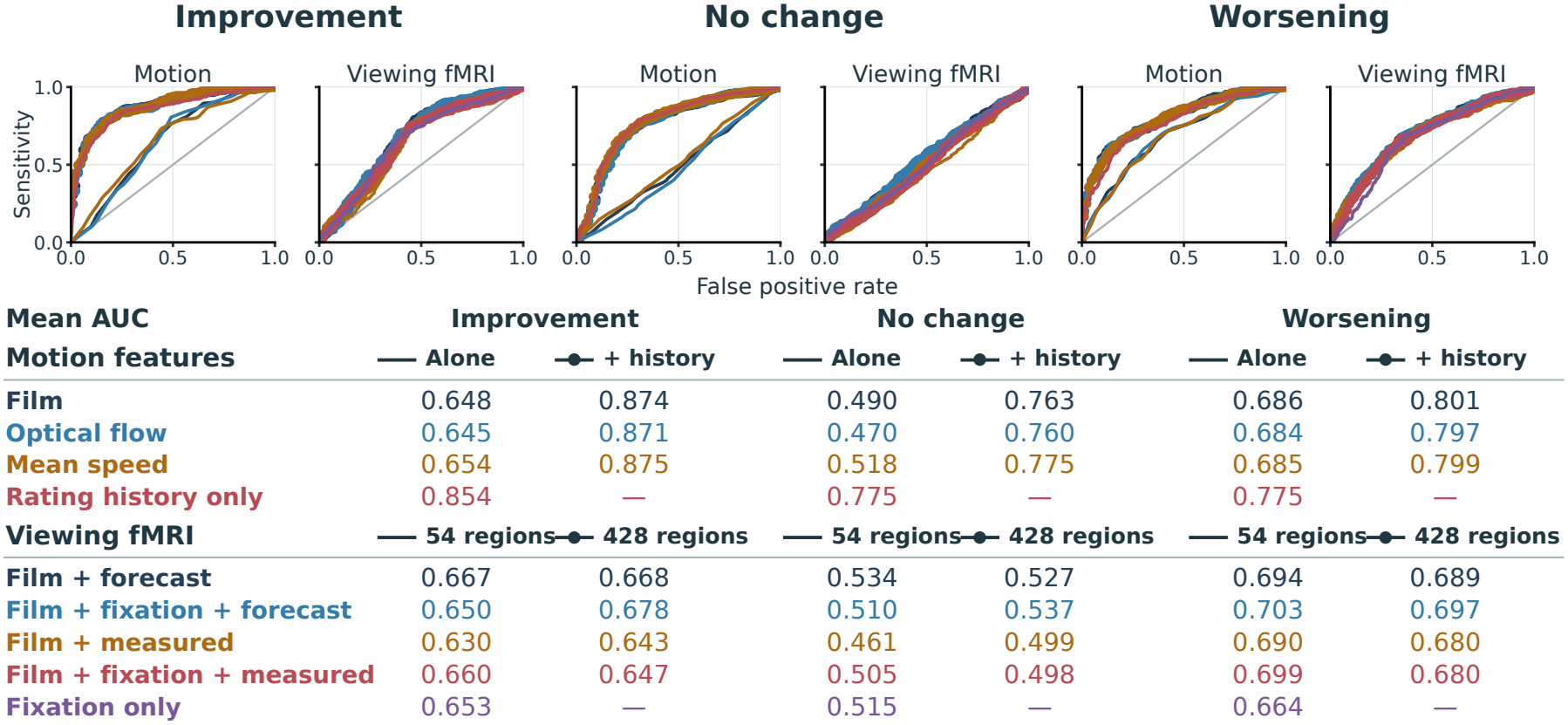
ROC curves and mean AUC for each symptom outcome. Left panels compare motion features with and without rating history. Right panels compare viewing fMRI from 54 visual–vestibular regions or all 428 regions. Circles mark the addition of rating history on the left and the 428-region curves on the right.

**Table 11:** Film motion. Without the film-type reference, mean balanced accuracy (%) differed by less than half a point across film embeddings, optical flow summarized separately for three equal time intervals in each film, and mean image speed over the entire film within either row. History alone reached 65.21%.

| Earlier ratings | Film | Optical flow | Mean speed |
|---|---|---|---|
| None | 47.87 | 48.11 | 47.77 |
| Full history | 68.20 | 68.05 | 67.74 |

**Table 12:** Region count. Each 54-region row is paired with the same inputs using all 428 regions. Balanced accuracy and class recall are in percent. The 54-region subset gave no consistent gain in balanced accuracy.

| Input | BA | Improvement | No change | Worsening |
|---|---|---|---|---|
| Film | 48.3 | 74.5 | 2.6 | 67.9 |
| Fixation | 47.2 | 63.5 | 13.9 | 64.3 |
| Film + fixation | 47.0 | 67.3 | 5.6 | 68.2 |
| Film + forecast 54 | 48.3 | 67.1 | 7.1 | 70.8 |
| Film + forecast 428 | 48.3 | 66.2 | 10.8 | 68.0 |
| Film + fixation + forecast 54 | 46.7 | 59.1 | 16.9 | 64.1 |
| Film + fixation + forecast 428 | 47.9 | 62.9 | 14.3 | 66.4 |
| Film + measured 54 | 48.4 | 71.2 | 2.2 | 71.9 |
| Film + measured 428 | 47.3 | 68.9 | 3.8 | 69.3 |
| Film + fixation + measured 54 | 47.7 | 66.2 | 6.5 | 70.3 |
| Film + fixation + measured 428 | 46.8 | 60.6 | 11.9 | 68.1 |

**Table 13.**
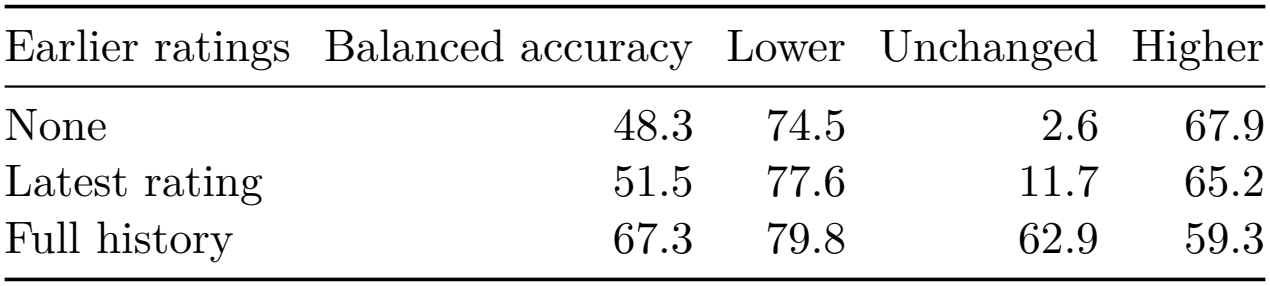
Table 13 breaks down the first row of **Table 10 by the patient’s observed change in severity. Table 13: Recall by symptom change (%) for the film model with and without earlier ratings.**

### E.5 Confusion matrices

Figure 12 shows the confusion matrices for the input comparisons in Section E.3 (panel A) and the film-feature and region-count comparisons in Section E.4 (panels B and C).

**Figure 12:**
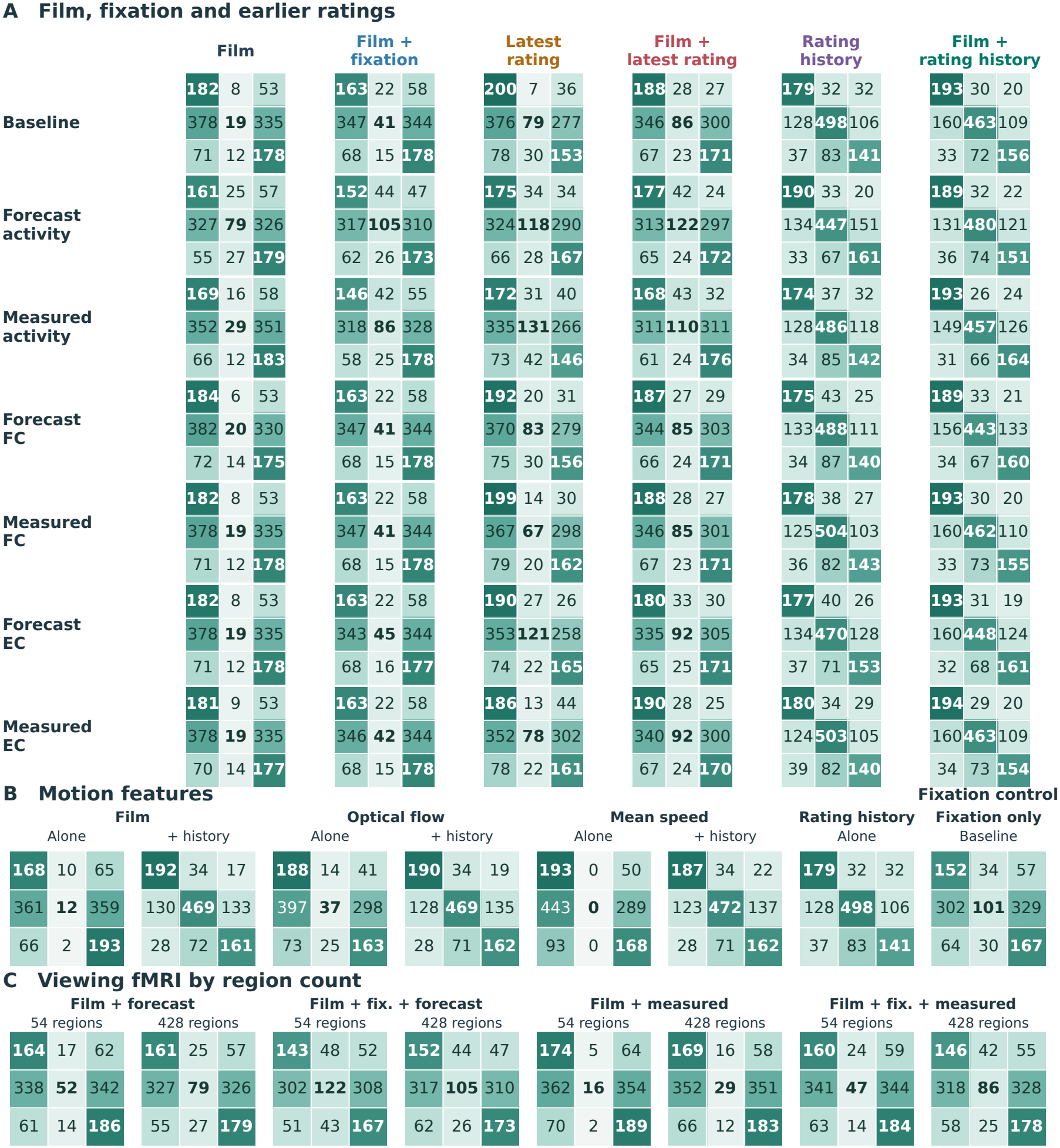
Rows show observed outcomes and columns show predictions. Both axes run from improvement to no change to worsening. Cells sum counts across five overlapping test sets (1,236 predictions per matrix). Each viewing counts once per test appearance. Shading gives the fraction of the observed class, and diagonal cells count correct predictions.

Entries are percentages averaged over the five patient splits. The last three columns give recall among viewings with each observed change.

### E.6 RR-AR training cohorts and symptom prediction

#### Training RR-AR on healthy controls, subacute patients or both yielded similar symptom prediction accuracy: within each rating-history setting, mean balanced accuracy differed by less than one percentage point across the three training cohorts

The connectivity analysis in Section 4.3 included both healthy controls (HC) and subacute patients (SA) in RR-AR training. The symptom analysis in Section 4.4 used forecasts from RR-AR trained only on controls. To assess whether this difference could explain the limited gain in symptom prediction, the comparison below varied the RR-AR training cohort while keeping the symptom prediction task fixed.

Within each of the five splits, all three models forecast the same viewings for the 14 test patients. RR-AR training used 30 HC, the 31 SA in the training set, or both. Both RR-AR and the symptom classifier excluded all test patients from training. Within each validation round, RR-AR excluded the validation fold and, for each classifier training example, the patient’s own fold. After model selection, each training patient received forecasts from a fit excluding that patient’s fold. Each test patient received forecasts from the full training set for that cohort. The same forecasts supplied all 428 regions for symptom prediction and the 54 regions used to assess group connectivity.

Values are means and sample standard deviations across five splits with overlapping test sets. The mixed training set differed from each single group in both size and composition. In Table 14, the HC and HC + SA rows show that mean balanced accuracy rose from 48.34% to 49.28% without earlier ratings. With full history, it fell by 0.47 percentage points, from 67.05% to 66.57% (difference calculated before rounding). Training RR-AR on SA alone yielded 48.43% and 67.38%, respectively. Requiring a positive forecast weight *b* left these accuracies unchanged.

**Table 14:** Group connectivity and symptom prediction on the same test patients. Each symptom classifier used the film. The first row omits the forecast.

|  | Group FC | Balanced accuracy (%) |  |
| RR-AR training set | *r* | No history | Full history |
|---|---|---|---|
| No forecast | — | 48.34 ± 3.14 | 67.34 ± 2.57 |
| 30 HC | 0.890 ± 0.009 | 48.34 ± 2.42 | 67.05 ± 4.58 |
| 30 HC + 31 SA | 0.882 ± 0.008 | 49.28 ± 3.41 | 66.57 ± 3.09 |
| 31 SA | 0.884 ± 0.006 | 48.43 ± 3.15 | 67.38 ± 4.07 |

#### Group connectivity maps also showed similar agreement across the three training cohorts

The group FC column reports the correlation between measured and predicted patient group maps across 1,431 edges. Each map averages Fisher-transformed correlations first over eligible films within each patient and then across patients before back-transformation (Appendix D). Adding patients to RR-AR training reduced mean map agreement from *r* = 0.890 to 0.882 as balanced accuracy rose by 0.94 percentage points. In this comparison, closer agreement at the group level did not translate into better prediction for individual patients.

